# Global Liver Cancer Incidence and Mortality in 2024: National Rankings and Age-Specific Patterns

**DOI:** 10.64898/2026.12.12.26370310

**Authors:** Xiaoling Yuan, Lanjing Zhang

**Author notes:** Correspondence to: Lanjing Zhang, Department of Chemical Biology, Ernest Mario School of Pharmacy, Rutgers University, Piscataway, NJ, 08854 USA.

## Abstract

**Purpose:** Liver cancer (LC) is a leading cause of cancer deaths worldwide, but its within-country rankings and age-specific burden in relation to national development are poorly understood. We thus examined 2024 national rankings and age-specific patterns.

**Methods:** We analyzed GLOBOCAN 2024 estimates for LC in 186 countries. LC was ranked among 34 cancers by country. Age-standardized rates (ASRs) and mortality-to-incidence ratios (MIRs) were examined by region, Human Development Index (HDI), income group and four age groups (0–14, 15–39, 40–64, 65+ years). HDI and gross national income (GNI) were correlated with age-specific ASRs.

**Results:** There were 843,045 new cases and 732,489 deaths (ASRs 7.9 and 6.8 per 100,000; MIR 0.86), 42% of them in China. LC ranked among the five most common cancers by new cases in 46 countries and by deaths in 90. It was the leading cause of cancer death in 14. Its MIR was lower in high-income countries (0.71) than in upper-middle-, lower-middle- and low-income countries (0.85, 0.92 and 0.93), and rose with age (0.52, 0.74, 0.81 and 0.91). Adults ≥65 years accounted for 53.4% of cases and 56.8% of deaths. HDI and GNI correlated inversely with incidence and mortality ASRs at 15–39 and 40–64 years (all P≤0.005) but not at ≥65 years, while HDI correlated with childhood incidence.

**Conclusions:** LC mortality remains close to incidence, with marked disparities by national development and age, and is the leading cause of cancer death in 14 countries. Age-specific rather than uniform control strategies are warranted.

## Introduction

Liver and intrahepatic biliary cancer (LC) was the third lethal and seventh most common cancer in 2024 worldwide.^1^ There were 843,045 (4.1% of all cancers) new LC cases and 732,489 (7.5% of all cancer) deaths related to LC in 2024.^1^ Despite the slight decreases in its incidence and mortality, LC remained the third lethal cancer and the sixth or seventh most common cancer in 2018, 2020, 2022 and 2024 worldwide.^1–4^ Therefore, the countries with high-ranking LC burdens should prioritize reducing LC incidence and mortality, through better research, timely public health policies and more healthcare resources. However, despite reported regional rankings of LC,^5–7^ the within-country rankings of LC’s incidence and mortality are largely unclear.

The age-standardized rate (ASR) of LC incidence in 2022 varied significantly by age (aged <15, 15-49 and 50+ years).^8^ Studies focusing on early-onset LC and geriatric LC also showed very different incidence ASRs of LC.^6,9^ However, LC’s mortality ASRs by age have not been reported. Even the LC incidence ASRs by age are poorly understood and have not been systematically examined. The socioeconomic factors linked to these ASRs are also mostly unknown.

Therefore, we aimed to systematically examine the within-country rankings of LC by new cases and related deaths in the 186 countries that were included in the latest (2024) GLOBOCAN database. We also aimed to study the incidence and mortality ASRs of LC, and their associated socioeconomic factors by 4 life-stages, namely children, adolescent and young adults (AYA),^10^ middle-age adults and older adults (0-14, 15-39, 40-64 and 65+ years).

## Methods

### Study design and data extraction

In this cross-sectional study, we systematically reported the worldwide estimates of the crude and ASRs of new cases and deaths related to LC in 2024. We also focused on the rankings of LC by country and the epidemiology of LC by age group worldwide.

GLOBOCAN was an international collaboration on the estimates of cancer incidence and mortality worldwide that was coordinated by the International Agency for Research on Cancer.^1^ We extracted the publicly available incidence and mortality data from its Cancer TODAY database (https://gco.iarc.who.int/today Data version: GLOBOCAN 2024 - 08.07.2026). The International Classification of Diseases 10th Revision (ICD-10) code of C22 was used to identify liver cancers. The Cancer TODAY database estimated the counts of new liver cancer cases, deaths related to liver cancer and population for incidence and mortality rates by sex and 18 age groups by 5-year interval (from 0-4 to 85+ years) for 186 countries and territories worldwide. The ASR was calculated using the 1966 Segi–Doll world standard population as reported previously.^1,11^ The cumulative risk of developing or dying from cancer before age 75 years was also estimated, without consideration of competing risks.^1,11^

The rankings of liver cancer incidence and mortality were based on the absolute counts of 34 surveyed cancers in a given country.^1^ When there was a tie in ranking, both cancers had the same ranking and the next ranking number was then skipped. For example, when cancers A and B were both ranked 3 in the country, the cancer C with the next highest count was ranked 5, instead of 4.

We reported the estimated epidemiology of liver cancer across 21 aggregated regions as defined by the United Nations Population Division and by countries classified according to the Human Development Index (HDI) excluding India and China, based on the latest (2023) Human Development Report from the United Nations Development Program.^12^ Analyses used both the absolute HDI and the four-tier HDI classification (low, medium, high, and very high) according to the United Nations Development Program.^12^ The World Bank each year classifies economies into 4 groups based on Gross National Income (GNI) per capita using the Atlas GNI method.^13^ The absolute GNI and the 4-tier GNI groups were used in the analyses.

Regional estimates reported by GLOBOCAN were derived from United Nations regional population denominators, that encompassed smaller countries and territories lacking standalone national cancer estimates, and were computed using unrounded age- and sex-specific rates.^1^ Consequently, regional totals differed slightly from the direct sum of individual country-level counts.

### Statistical analysis

We calculated the mortality-to-incidence ratio (MIR) by dividing the mortality rate with the incidence rate, as an indicator of cancer management outcomes.^14^ ASR- and crude rate-based MIRs were both computed. 95% uncertainty intervals were estimated using the standard error of the crude rates of liver cancer incidence and liver cancer related mortality as described previously.^11^ The standard error was adjusted for three factors, namely timeliness, national coverage extent and data quality.

The chi-square or Fisher exact test was used to assess associations of age group with sex, HDI group, World Bank income group and UN regions regarding the counts of new cases and liver cancer related deaths, respectively. Effect sizes were quantified using Cramér’s V.^15,16^ The association with Cramér’s V of 0-0.05 was considered very weak, 0.06-0.10 weak, 0.11-0.15 moderate, 0.16-0.25 strong, and >0.25 very strong.^16^ Micronesia and Polynesia could not be included in the association analysis on UN regions because they had no cases in the 0-14- and 15-39-years age groups.

We calculated Pearson’s correlation coefficients (r) of HDI and GNI with the incidence and mortality ASRs by age group, respectively, and used the Student’s *t* test to determine statistical significance. A sensitivity analysis using Spearman’s coefficient and test was conducted by age group. Statistical analyses were performed using Stata (version 18. College Station, TX: StataCorp LLC). Statistical significance was defined as a two-sided adjusted *P* value<0.05.

## Results

### Worldwide incidence, mortality and MIR

There were 843,045 new liver cancer cases and 732,489 liver cancer related deaths worldwide in 2024 (**Table 1**). The ASRs of incidence and mortality were 7.9 and 6.8 per 100,000, respectively. The ASR MIR was 0.86 and similar to the crude-rate based MIR (0.87).

**Table 1.** Estimated incidence, mortality, and mortality-incidence ratio of liver cancer by sex, world region, word bank group and human development index, in 2024.

|  | **New cases** |  |  |  |  |  |  | **Related deaths** |  |  |  |  |  |  | **MIR** |  |
|  | Count | 95% UI low | 95% UI high | ASR (World) | Crude rate | Cumul-ative risk | % | Count | 95% UI low | 95% UI high | ASR (World) | Crude rate | Cumu-lative risk | % | ASR (World) | Crude rate |
|---|---|---|---|---|---|---|---|---|---|---|---|---|---|---|---|---|
| **World\*** | 843045 |  |  | 7.9 | 10.4 | 0.93 | 100.00 | 732489 |  |  | 6.8 | 9.0 | 0.78 | 100.00 | 0.86 | 0.87 |
| **Sex** |  |  |  |  |  |  |  |  |  |  |  |  |  |  |  |  |
| Females | 256252 |  |  | 4.3 | 6.4 | 0.49 | 30.41 | 227734 |  |  | 3.7 | 5.7 | 0.42 | 31.10 | 0.86 | 0.89 |
| Males | 586418 |  |  | 11.8 | 14.4 | 1.40 | 69.59 | 504415 |  |  | 10.1 | 12.4 | 1.20 | 68.90 | 0.86 | 0.86 |
| **HDI excluding China and India** |  |  |  |  |  |  |  |  |  |  |  |  |  |  |  |  |
| China | 354143 | 349756 | 358585 | 13.8 | 25.2 | 1.60 | 42.03 | 303783 | 299412 | 308218 | 11.5 | 21.6 | 1.30 | 41.49 | 0.83 | 0.86 |
| India | 42037 | 39145 | 45143 | 2.8 | 2.9 | 0.35 | 4.99 | 39408 | 38307 | 40541 | 2.7 | 2.7 | 0.33 | 5.38 | 0.96 | 0.93 |
| Low HDI country | 41964 | 34167 | 51540 | 5.5 | 3.2 | 0.63 | 4.98 | 37950 | 30541 | 47157 | 5.1 | 2.9 | 0.59 | 5.18 | 0.93 | 0.91 |
| Medium HDI country (but India) | 57151 | 51560 | 63349 | 7.7 | 6.4 | 0.89 | 6.78 | 52901 | 47583 | 58813 | 7.2 | 5.9 | 0.84 | 7.23 | 0.94 | 0.92 |
| High HDI country (but China) | 111586 | 103805 | 119950 | 6.8 | 8.1 | 0.80 | 13.24 | 102954 | 98549 | 107556 | 6.3 | 7.5 | 0.74 | 14.06 | 0.93 | 0.93 |
| Very high HDI country | 235787 | 232107 | 239525 | 6.6 | 14.2 | 0.78 | 27.98 | 195153 | 191882 | 198480 | 5.1 | 11.7 | 0.59 | 26.65 | 0.77 | 0.82 |
| **World bank income group** |  |  |  |  |  |  |  |  |  |  |  |  |  |  |  |  |
| High income | 182414 | 180045 | 184814 | 6.3 | 15.1 | 0.75 | 21.68 | 144761 | 142687 | 146866 | 4.5 | 12.0 | 0.52 | 19.81 | 0.71 | 0.79 |
| Upper middle income | 448570 | 441675 | 455572 | 10.7 | 17.6 | 1.30 | 53.32 | 392341 | 386067 | 398717 | 9.1 | 15.4 | 1.10 | 53.69 | 0.85 | 0.88 |
| Lower middle income | 174335 | 164661 | 184577 | 5.3 | 4.9 | 0.63 | 20.72 | 161026 | 154402 | 167934 | 4.9 | 4.5 | 0.59 | 22.04 | 0.92 | 0.92 |
| Low income | 35885 | 29214 | 44079 | 8.1 | 4.7 | 0.92 | 4.27 | 32610 | 26195 | 40596 | 7.5 | 4.2 | 0.87 | 4.46 | 0.93 | 0.89 |
| **UN region\*** |  |  |  |  |  |  |  |  |  |  |  |  |  |  |  |  |
| Northern America | 46492 | 46136 | 46851 | 5.8 | 12.1 | 0.73 | 5.51 | 35234 | 34930 | 35540 | 4.1 | 9.1 | 0.50 | 4.81 | 0.71 | 0.75 |
| Eastern Asia | 425329 | 420437 | 430278 | 13.7 | 26.4 | 1.60 | 50.45 | 356687 | 351911 | 361528 | 11.1 | 22.2 | 1.30 | 48.70 | 0.81 | 0.84 |
| Eastern Africa | 12671 | 9920 | 16185 | 4.4 | 2.5 | 0.49 | 1.50 | 11232 | 8504 | 14835 | 4.0 | 2.2 | 0.45 | 1.53 | 0.91 | 0.88 |
| Middle Africa | 7783 | 5885 | 10292 | 6.7 | 3.7 | 0.75 | 0.92 | 6939 | 5163 | 9325 | 6.1 | 3.3 | 0.70 | 0.95 | 0.91 | 0.89 |
| Northern Africa | 27547 | 24245 | 31298 | 11.6 | 10.1 | 1.40 | 3.27 | 24979 | 21709 | 28742 | 10.5 | 9.2 | 1.30 | 3.41 | 0.91 | 0.91 |
| Southern Africa | 2540 | 2238 | 2883 | 3.7 | 3.5 | 0.42 | 0.30 | 2302 | 2228 | 2379 | 3.3 | 3.2 | 0.39 | 0.31 | 0.89 | 0.91 |
| Western Africa | 18766 | 15341 | 22955 | 7.0 | 4.1 | 0.77 | 2.23 | 16715 | 13565 | 20596 | 6.4 | 3.7 | 0.71 | 2.28 | 0.91 | 0.90 |
| Caribbean | 3654 | 3143 | 4248 | 5.7 | 8.2 | 0.67 | 0.43 | 3376 | 2933 | 3886 | 5.2 | 7.6 | 0.61 | 0.46 | 0.91 | 0.93 |
| Central America | 12108 | 11535 | 12709 | 6.0 | 6.6 | 0.67 | 1.44 | 11497 | 11187 | 11815 | 5.7 | 6.3 | 0.64 | 1.57 | 0.95 | 0.95 |
| South-Eastern Asia | 91188 | 85316 | 97465 | 11.3 | 13.1 | 1.40 | 10.82 | 84799 | 79260 | 90725 | 10.5 | 12.2 | 1.30 | 11.58 | 0.93 | 0.93 |
| South Central Asia | 65393 | 62355 | 68579 | 3.2 | 3.1 | 0.38 | 7.76 | 61311 | 59274 | 63418 | 3.0 | 2.9 | 0.36 | 8.37 | 0.94 | 0.94 |
| Western Asia | 9609 | 8539 | 10813 | 3.4 | 3.1 | 0.42 | 1.14 | 8882 | 7901 | 9984 | 3.2 | 2.9 | 0.39 | 1.21 | 0.94 | 0.94 |
| Eastern Europe | 23367 | 21699 | 25164 | 4.0 | 8.2 | 0.48 | 2.77 | 22506 | 21777 | 23259 | 3.7 | 7.9 | 0.45 | 3.07 | 0.93 | 0.96 |
| Northern Europe | 11720 | 11377 | 12073 | 4.5 | 10.8 | 0.53 | 1.39 | 10465 | 10126 | 10815 | 3.7 | 9.6 | 0.42 | 1.43 | 0.82 | 0.89 |
| Southern Europe | 24896 | 24018 | 25806 | 6.2 | 16.5 | 0.73 | 2.95 | 21453 | 20688 | 22246 | 4.8 | 14.2 | 0.55 | 2.93 | 0.77 | 0.86 |
| Western Europe | 27051 | 25976 | 28170 | 5.2 | 13.5 | 0.64 | 3.21 | 24137 | 23514 | 24776 | 4.2 | 12.1 | 0.50 | 3.30 | 0.81 | 0.90 |
| Australia-New Zealand | 3447 | 3294 | 3607 | 5.7 | 10.8 | 0.67 | 0.41 | 2978 | 2840 | 3123 | 4.1 | 9.3 | 0.47 | 0.41 | 0.72 | 0.86 |
| Melanesia | 1123 | 866 | 1457 | 12.2 | 8.7 | 1.40 | 0.13 | 959 | 704 | 1307 | 10.5 | 7.4 | 1.30 | 0.13 | 0.86 | 0.85 |
| South America | 28244 | 25920 | 30776 | 4.5 | 6.5 | 0.50 | 3.35 | 25945 | 25130 | 26786 | 4.1 | 6.0 | 0.46 | 3.54 | 0.91 | 0.92 |
| Micronesia | 70 | 65 | 75 | 11.9 | 13.3 | 1.50 | 0.01 | 54 | 50 | 58 | 9.1 | 10.3 | 1.10 | 0.01 | 0.76 | 0.77 |
| Polynesia | 47 | 43 | 52 | 6.0 | 6.8 | 0.74 | 0.01 | 39 | 35 | 43 | 5.0 | 5.7 | 0.62 | 0.01 | 0.83 | 0.84 |

Note: ASR, age-standardized rate, per 100,000; HDI, human development index; UN, United Nation; UI, Uncertainty intervals.
\*, The World and United Nations’ regional totals reflected official GLOBOCAN aggregate estimates, that incorporated smaller territories without standalone national data and unrounded calculations, and therefore did not equal the exact sum of the listed countries or other factors.

Males continued to dominate the new cases and liver cancer related deaths (69.59% and 68.90% of the population, respectively) as shown in the 2021 and 2022 data.^17,18^ The ASRs of incidence and mortality were 11.8 and 10.1 per 100,000 in males, respectively, and 4.3 and 3.7 per 100,000 in females.

China accounted for 42.03% new cases and 41.49% related deaths of the world (**Table 1**), followed by the High HDI country (but China) category’s 27.98% and 26.65%, respectively. China’s ASRs of incidence and mortality were 13.8 and 11.5 per 100,000, while the highest incidence and mortality ASRs of other HDI groups were both seen in the Medium HDI country (but India) category.

Among the 4 World Bank income groups, the Upper middle income group had the highest incidence and mortality ASRs (10.7 and 9.1 per 100,000, respectively), while the Lower middle income group had the lowest ASRs (5.3 and 4.9 per 100,000, respectively).

Among the 21 UN regions, 5 regions reported an incidence ASR higher than 10 per 100,000, including Eastern Asia (13.7), Melanesia (12.2), Micronesia (11.9), Northern Africa (11.6), and South-Eastern Asia (11.3). These regions also had highest mortality ASRs.

### Rankings by country

Among the 186 countries, liver cancer was one of the top 5 most common cancer by new cases in 46 countries worldwide (**Table 2 and Supplementary Table 1**). It was ranked as the most common cancer by new cases in 5 countries. It was ranked the second most common cancer by new cases in 6 countries, namely Egypt, Democratic People’s Republic of Korea, Guatemala, Niger, Myanmar, Burkina Faso, and the third most common cancer in 14 countries.

**Table 2.** Within country rankings by estimated new cases and deaths of liver cancer in selected countries, in 2024.

| **Ranking by new cases** | **Country** | **New cases** | **95% UI low** | **95% UI high** | **ASR (World)** | **Crude rate** | **Cumulative risk** | **Ranking by deaths** | **Country** | **Related Deaths** | **95% UI low** | **95% UI high** | **ASR (World)** | **Crude rate** | **Cumulative risk** |
|---|---|---|---|---|---|---|---|---|---|---|---|---|---|---|---|
| 1 | Mongolia | 2230 | 1987 | 2503 | 75.3 | 64.2 | 8.40 | 1 | Mongolia | 1867 | 1697 | 2054 | 63.9 | 53.7 | 7.20 |
| 1 | The Republic of the Gambia | 503 | 281 | 901 | 31.0 | 18.2 | 3.50 | 1 | Lao People's Democratic Republic | 1711 | 1510 | 1938 | 28.8 | 22.0 | 3.40 |
| 1 | Lao People's Democratic Republic | 1861 | 1643 | 2108 | 31.0 | 24.0 | 3.70 | 1 | The Republic of the Gambia | 450 | 248 | 816 | 28.4 | 16.3 | 3.20 |
| 1 | Thailand | 26276 | 24446 | 28244 | 20.1 | 36.7 | 2.40 | 1 | Egypt | 21018 | 17007 | 25975 | 21.7 | 18.0 | 2.60 |
| 1 | Cambodia | 3032 | 2631 | 3494 | 19.1 | 17.2 | 2.40 | 1 | Thailand | 24705 | 22736 | 26844 | 18.8 | 34.5 | 2.30 |
| 2 | Egypt | 23287 | 19215 | 28222 | 24.0 | 20.0 | 2.90 | 1 | Cambodia | 2909 | 2525 | 3352 | 18.4 | 16.5 | 2.30 |
| 2 | Korea, Democratic People's Republic of | 8912 | 7625 | 10416 | 21.1 | 33.6 | 2.50 | 1 | Guatemala | 2289 | 1953 | 2682 | 17.7 | 12.4 | 2.00 |
| 2 | Guatemala | 2400 | 1977 | 2914 | 18.5 | 13.0 | 2.10 | 1 | Niger | 2000 | 1532 | 2611 | 15.3 | 7.4 | 1.80 |
| 2 | Niger | 2230 | 1718 | 2894 | 16.7 | 8.3 | 2.00 | 1 | Senegal | 1705 | 941 | 3089 | 14.9 | 9.2 | 1.70 |
| 2 | Myanmar | 8874 | 5662 | 13908 | 14.7 | 16.3 | 1.70 | 1 | Guinea-Bissau | 191 | 105 | 346 | 14.7 | 8.7 | 1.70 |
| 2 | Burkina Faso | 1501 | 1254 | 1797 | 11.9 | 6.4 | 1.40 | 1 | Solomon Islands | 57 | 42 | 77 | 10.9 | 7.0 | 1.10 |
| 3 | Senegal | 1926 | 1063 | 3489 | 16.3 | 10.4 | 1.80 | 1 | Burkina Faso | 1325 | 1102 | 1593 | 10.9 | 5.6 | 1.30 |
| 3 | Guinea-Bissau | 215 | 119 | 390 | 15.9 | 9.8 | 1.80 | 1 | Nicaragua | 568 | 440 | 733 | 9.9 | 8.2 | 1.10 |
| 3 | Ghana | 2975 | 2327 | 3804 | 11.7 | 8.6 | 1.20 | 1 | Vanuatu | 21 | 15 | 29 | 9.5 | 6.4 | 1.10 |
| 3 | Equatorial Guinea | 104 | 55 | 195 | 7.4 | 5.5 | 0.78 | 2 | Korea, Democratic People's Republic of | 8432 | 7215 | 9855 | 19.8 | 31.8 | 2.40 |
| 4 | Chad | 2064 | 1394 | 3056 | 20.9 | 10.2 | 2.30 | 2 | Chad | 1821 | 1143 | 2902 | 19.1 | 9.0 | 2.20 |
| 4 | Guinea | 1085 | 720 | 1635 | 11.7 | 7.4 | 1.20 | 2 | Myanmar | 8156 | 5126 | 12977 | 13.5 | 15.0 | 1.60 |
| 4 | Viet Nam | 14591 | 12750 | 16698 | 11.5 | 14.5 | 1.40 | 2 | China | 303783 | 299412 | 308218 | 11.5 | 21.6 | 1.30 |
| 4 | Vanuatu | 25 | 18 | 34 | 11.1 | 7.6 | 1.20 | 2 | Viet Nam | 13664 | 11700 | 15957 | 10.8 | 13.5 | 1.30 |
| 4 | Sierra Leone | 542 | 272 | 1079 | 9.8 | 6.3 | 1.10 | 2 | Guinea | 959 | 588 | 1565 | 10.7 | 6.5 | 1.20 |
| 4 | Côte d'Ivoire | 1696 | 1440 | 1998 | 9.1 | 5.3 | 0.95 | 2 | Ghana | 2640 | 2054 | 3394 | 10.6 | 7.7 | 1.20 |
| 4 | Liberia | 315 | 174 | 571 | 8.8 | 5.6 | 0.93 | 2 | Korea, Republic of | 12763 | 12184 | 13370 | 9.7 | 24.7 | 1.10 |
| 4 | Congo, Republic of | 352 | 221 | 560 | 8.7 | 5.6 | 0.89 | 2 | Guam | 26 | 23 | 29 | 9.4 | 15.5 | 1.10 |
| 4 | Mauritania | 260 | 131 | 518 | 8.5 | 5.0 | 0.94 | 2 | Sierra Leone | 483 | 243 | 962 | 9.0 | 5.6 | 1.00 |
| 4 | Central African Republic | 175 | 98 | 312 | 8.3 | 3.3 | 0.95 | 2 | Sudan | 2289 | 1331 | 3936 | 8.6 | 4.5 | 0.97 |
| 4 | Togo | 499 | 275 | 904 | 8.3 | 5.2 | 0.95 | 2 | Equatorial Guinea | 96 | 51 | 180 | 6.9 | 5.1 | 0.74 |
| 4 | Gabon | 137 | 81 | 232 | 7.3 | 5.4 | 0.77 | 2 | Gabon | 125 | 67 | 235 | 6.8 | 4.9 | 0.73 |
| 4 | Nepal | 1623 | 1012 | 2604 | 6.1 | 5.5 | 0.73 | 2 | Oman | 169 | 91 | 314 | 5.9 | 3.2 | 0.76 |
| 4 | Sao Tome and Principe | 8 | 4 | 15 | 5.4 | 3.4 | 0.68 | 2 | Djibouti | 54 | 29 | 101 | 5.8 | 4.6 | 0.74 |
| 5 | China | 354143 | 349756 | 358585 | 13.8 | 25.2 | 1.60 | 3 | Papua New Guinea | 773 | 444 | 1345 | 10.8 | 7.3 | 1.40 |
| 5 | Guam | 33 | 29 | 37 | 12.3 | 19.7 | 1.50 | 3 | Haiti | 864 | 561 | 1331 | 9.9 | 7.3 | 1.20 |
| 5 | Armenia | 581 | 435 | 775 | 11.3 | 19.5 | 1.30 | 3 | Armenia | 510 | 405 | 642 | 9.7 | 17.2 | 1.10 |
| 5 | Nicaragua | 614 | 443 | 851 | 10.7 | 8.9 | 1.20 | 3 | Fiji | 76 | 47 | 124 | 8.2 | 8.2 | 0.95 |
| 5 | Singapore | 936 | 768 | 1141 | 9.0 | 16.1 | 1.00 | 3 | Liberia | 283 | 156 | 513 | 8.1 | 5.0 | 0.87 |
| 5 | Sudan | 2424 | 1427 | 4119 | 9.0 | 4.8 | 1.00 | 3 | Congo, Republic of | 313 | 179 | 548 | 8.0 | 4.9 | 0.84 |
| 5 | Philippines | 8638 | 8149 | 9156 | 8.9 | 7.5 | 1.00 | 3 | Central African Republic | 158 | 89 | 282 | 7.7 | 3.0 | 0.90 |
| 5 | Mozambique | 1616 | 952 | 2743 | 8.0 | 4.7 | 0.84 | 3 | Togo | 450 | 248 | 815 | 7.6 | 4.7 | 0.89 |
| 5 | Indonesia | 24489 | 22406 | 26765 | 7.9 | 8.6 | 0.92 | 3 | Bolivia (Plurinational State of) | 803 | 543 | 1187 | 7.4 | 6.5 | 0.74 |
| 5 | Benin | 561 | 339 | 928 | 6.7 | 3.9 | 0.78 | 3 | Indonesia | 22642 | 20676 | 24795 | 7.3 | 8.0 | 0.86 |
| 5 | Congo, Democratic Republic of | 3606 | 2015 | 6452 | 6.2 | 3.3 | 0.70 | 3 | New Caledonia | 32 | 23 | 45 | 7.3 | 10.9 | 0.95 |
| 5 | Malaysia | 2367 | 1319 | 4246 | 6.2 | 6.7 | 0.74 | 3 | Kyrgyzstan | 409 | 319 | 525 | 6.6 | 5.7 | 0.82 |
| 5 | Djibouti | 54 | 29 | 101 | 5.8 | 4.6 | 0.74 | 3 | Singapore | 693 | 565 | 850 | 6.3 | 11.9 | 0.67 |
| 5 | Eritrea | 129 | 69 | 241 | 5.7 | 3.7 | 0.71 | 3 | Benin | 511 | 283 | 923 | 6.2 | 3.5 | 0.69 |
| 5 | Mali | 665 | 395 | 1120 | 5.6 | 2.7 | 0.58 | 3 | El Salvador | 418 | 323 | 542 | 5.7 | 6.6 | 0.61 |
| 5 | South Sudan | 393 | 195 | 792 | 5.5 | 3.3 | 0.63 | 3 | Nepal | 1504 | 937 | 2413 | 5.6 | 5.1 | 0.68 |
| 5 | Nigeria | 3783 | 2748 | 5208 | 2.8 | 1.6 | 0.31 | 3 | Eritrea | 121 | 65 | 226 | 5.4 | 3.4 | 0.66 |
|  |  |  |  |  |  |  |  | 3 | Sao Tome and Principe | 8 | 4 | 15 | 5.4 | 3.4 | 0.68 |
|  |  |  |  |  |  |  |  | 3 | Comoros | 35 | 19 | 63 | 5.3 | 4.0 | 0.60 |
|  |  |  |  |  |  |  |  | 3 | Madagascar | 1064 | 590 | 1920 | 5.2 | 3.3 | 0.56 |
|  |  |  |  |  |  |  |  | 3 | Pakistan | 6619 | 5572 | 7863 | 4.0 | 2.6 | 0.49 |
|  |  |  |  |  |  |  |  | 3 | Azerbaijan | 466 | 349 | 622 | 3.6 | 4.5 | 0.44 |

Note: ASR, age-standardized rate, per 100,000; UI, Uncertainty intervals.

By contrast, liver cancer was one of the top 5 most common cancer by related deaths in 90 of the 186 countries worldwide (**Table 2 and Supplementary Table 1**). It was ranked as the most common cancer by cancer-related deaths in 14 countries, including Mongolia, Lao People’s Democratic Republic, The Republic of the Gambia, Egypt, Thailand, Cambodia, Guatemala, Niger, Senegal, Guinea-Bissau, Solomon Islands, Burkina Faso, Nicaragua, and Vanuatu. It was also ranked the second most common cancer by cancer-related deaths in 15 countries.

Among the 5 countries with liver cancer as the most common cancer, the incidence ASRs of Mongolia, The Republic of the Gambia, Lao People’s Democratic Republic, Thailand, and Cambodia were 75.3, 31.0, 31.0, 20.1 and 19.1 and per 100,000, respectively, while their mortality ASRs were 63.9, 28.8, 28.4, 18.8, and 18.4 per 100,000, respectively. Egypt had LC as the second most common cancer by new cases, but the most common one by related deaths. Its ASRs of incidence and mortality were 24.0 and 21.7 per 100,000, respectively, and were among the highest in the world.

Despite being the 4^th^ common cancer by new cases in Chad, Guinea, Viet Nam, and Vanuatu, LC was the top 1 or 2 cancer by related deaths in these countries. Similarly, LC was the fifth most common cancer by new cases in China, Guam, Armenia, Nicaragua and Indonesia, but top 1, 2 or 3 cancer by related deaths there.

### Age-specific groups

The counts of new cases and cancer-related deaths that missed age information accounted for ≤0.05% of new cases (377/843,045) or related deaths (340/732,489). Among the 842,668 new LC cases with age information, 3847 (0.5%) cases in the 0-14 years group, 31,070 (3.7%) in the 15-39 years group, 357,603 (42.4%) in the 40-64 years group and 450,148 (53.4%) in the 65+ years group (**Table 3 and Supplementary Table 2**). Their incidence ASRs were 0.21, 0.92, 15.60 and 51.70 per 100,000, respectively.

**Table 3.** Estimated age-specific incidence of liver cancer by sex, world region, word bank group and human development index, in 2024.

|  | **0-14 years** |  |  | **15-39 years** |  |  | **40-64 years** |  |  | **65+ years** |  |  | **P value** | **Cramer's V** |
|  | Count | ASR (World) | Crude rate | Count | ASR (World) | Crude rate | Count | ASR (World) | Crude rate | Count | ASR (World) | Crude rate |  |  |
|---|---|---|---|---|---|---|---|---|---|---|---|---|---|---|
| **World\*, n** | 3847 | 0.21 | 0.19 | 31070 | 0.92 | 1.00 | 357603 | 15.60 | 16.00 | 450148 | 51.70 | 53.90 |  |  |
| **%** | 0.5% |  |  | 3.7% |  |  | 42.4% |  |  | 53.4% |  |  |  |  |
| **Sex** |  |  |  |  |  |  |  |  |  |  |  |  | < 0.001 | 0.134 |
| Females | 1650 | 0.19 | 0.17 | 8805 | 0.54 | 0.60 | 83891 | 7.30 | 7.50 | 161905 | 32.40 | 35.20 |  |  |
| Males | 2197 | 0.23 | 0.21 | 22265 | 1.30 | 1.40 | 273712 | 24.10 | 24.60 | 288243 | 75.10 | 76.90 |  |  |
| **HDI category** |  |  |  |  |  |  |  |  |  |  |  |  | < 0.001 | 0.159 |
| China | 510 | 0.30 | 0.23 | 11903 | 2.00 | 2.60 | 165595 | 29.80 | 32.20 | 176135 | 79.10 | 81.60 |  |  |
| India | 495 | 0.15 | 0.14 | 2153 | 0.32 | 0.35 | 21029 | 5.70 | 5.60 | 18360 | 17.60 | 17.70 |  |  |
| Very HDI country | 707 | 0.31 | 0.26 | 2355 | 0.38 | 0.44 | 68554 | 11.40 | 12.60 | 164171 | 49.60 | 53.90 |  |  |
| Low HDI country | 725 | 0.14 | 0.13 | 6925 | 1.40 | 1.30 | 22022 | 11.60 | 10.80 | 12292 | 28.90 | 28.90 |  |  |
| High HDI country (but China) | 949 | 0.32 | 0.29 | 3283 | 0.56 | 0.62 | 52067 | 13.30 | 13.20 | 55287 | 45.60 | 46.50 |  |  |
| Medium HDI country (but India) | 461 | 0.17 | 0.16 | 4451 | 1.20 | 1.20 | 28336 | 15.20 | 14.50 | 23903 | 48.80 | 49.10 |  |  |
| **World bank income group** |  |  |  |  |  |  |  |  |  |  |  |  | < 0.001 | 0.155 |
| High income | 494 | 0.31 | 0.26 | 1480 | 0.33 | 0.39 | 46231 | 10.30 | 11.60 | 134209 | 50.40 | 55.80 |  |  |
| Upper middle income | 1186 | 0.30 | 0.25 | 14082 | 1.30 | 1.60 | 202113 | 22.30 | 23.70 | 231189 | 65.50 | 67.70 |  |  |
| Lower middle income | 1706 | 0.18 | 0.17 | 10024 | 0.65 | 0.69 | 90810 | 11.00 | 10.60 | 71795 | 31.80 | 32.00 |  |  |
| Low income | 442 | 0.14 | 0.14 | 5443 | 1.90 | 1.80 | 17994 | 16.30 | 15.30 | 12006 | 47.20 | 47.50 |  |  |
| **UN region\*** |  |  |  |  |  |  |  |  |  |  |  |  | < 0.001 | 0.168 |
| Northern America | 233 | 0.41 | 0.35 | 613 | 0.41 | 0.47 | 13144 | 9.50 | 10.90 | 32502 | 45.30 | 46.60 |  |  |
| Eastern Asia | 599 | 0.31 | 0.24 | 12363 | 1.80 | 2.40 | 183595 | 28.90 | 31.30 | 228772 | 81.80 | 85.90 |  |  |
| Eastern Africa | 309 | 0.15 | 0.15 | 2833 | 1.50 | 1.40 | 5934 | 8.50 | 7.90 | 3595 | 23.90 | 23.90 |  |  |
| Middle Africa | 68 | 0.07 | 0.07 | 1597 | 2.10 | 2.00 | 4111 | 14.40 | 13.60 | 2007 | 32.70 | 32.50 |  |  |
| Northern Africa | 119 | 0.15 | 0.14 | 599 | 0.54 | 0.56 | 17291 | 28.20 | 27.10 | 9538 | 61.30 | 62.00 |  |  |
| Southern Africa | 28 | 0.15 | 0.14 | 294 | 0.83 | 0.94 | 1215 | 7.20 | 6.90 | 1003 | 21.30 | 21.60 |  |  |
| Western Africa | 214 | 0.12 | 0.11 | 3809 | 2.30 | 2.10 | 10138 | 14.90 | 14.00 | 4605 | 33.70 | 33.20 |  |  |
| Caribbean | 14 | 0.16 | 0.14 | 126 | 0.71 | 0.76 | 1390 | 10.20 | 10.80 | 2124 | 40.80 | 43.00 |  |  |
| Central America | 247 | 0.58 | 0.53 | 324 | 0.42 | 0.43 | 3881 | 8.40 | 8.30 | 7656 | 51.00 | 54.20 |  |  |
| South-Eastern Asia | 451 | 0.31 | 0.27 | 3314 | 1.10 | 1.20 | 44293 | 22.00 | 22.00 | 43130 | 76.00 | 76.70 |  |  |
| South Central Asia | 886 | 0.17 | 0.15 | 3277 | 0.34 | 0.37 | 32916 | 6.40 | 6.20 | 28314 | 19.50 | 19.60 |  |  |
| Western Asia | 147 | 0.19 | 0.17 | 313 | 0.22 | 0.24 | 3959 | 5.70 | 5.20 | 5190 | 26.80 | 27.40 |  |  |
| Eastern Europe | 98 | 0.27 | 0.21 | 317 | 0.30 | 0.36 | 8050 | 7.60 | 8.10 | 14902 | 27.50 | 28.40 |  |  |
| Northern Europe | 45 | 0.29 | 0.25 | 124 | 0.32 | 0.36 | 2807 | 7.10 | 8.10 | 8744 | 36.30 | 40.60 |  |  |
| Southern Europe | 18 | 0.12 | 0.09 | 118 | 0.28 | 0.29 | 7217 | 11.40 | 12.90 | 17543 | 45.40 | 50.80 |  |  |
| Western Europe | 51 | 0.19 | 0.17 | 222 | 0.33 | 0.38 | 6833 | 8.40 | 10.20 | 19945 | 41.50 | 45.00 |  |  |
| Australia-New Zealand | 17 | 0.33 | 0.30 | 28 | 0.24 | 0.26 | 1291 | 12.00 | 13.10 | 2111 | 35.20 | 37.50 |  |  |
| Melanesia | 32 | 0.79 | 0.75 | 74 | 1.30 | 1.40 | 634 | 24.40 | 23.00 | 383 | 76.50 | 76.00 |  |  |
| South America | 271 | 0.32 | 0.29 | 727 | 0.40 | 0.43 | 9016 | 6.90 | 7.00 | 18230 | 36.90 | 39.40 |  |  |
| Micronesia* | <5 | 0.00 | 0.00 | <5 | 0.00 | 0.00 | 31 | 21.80 | 23.40 | 39 | 91.90 | 92.90 |  |  |
| Polynesia* | <5 | 0.00 | 0.00 | <5 | 0.37 | 0.41 | 35 | 17.90 | 18.80 | 11 | 19.20 | 18.30 |  |  |

Note: ASR, age-standardized rate, per 100,000; HDI, human development index; UN, United Nation; UI, Uncertainty intervals; \*, excluded in the association analyses. P values of chi-square test are shown.
\* The World and United Nations’ regional totals reflected official GLOBOCAN aggregate estimates, that incorporated smaller territories without standalone national data and unrounded calculations, and therefore did not equal the exact sum of the listed countries or other factors.

Among the 732,149 liver-cancer related deaths with age information, 1,967 (0.3%) related deaths in the 0-14 years group, 23,034 (3.1%) in the 15-39 years group, 291,035 (39.8%) in the 40-64 years group and 416,113 (56.8%) in the 65+ years group (**Table 4 and Supplementary Table 2**).

**Table 4.**
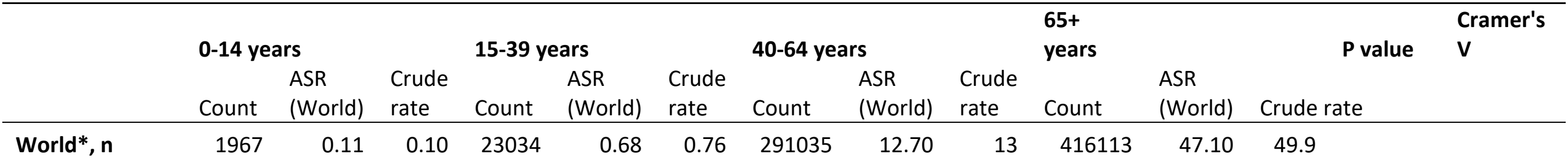
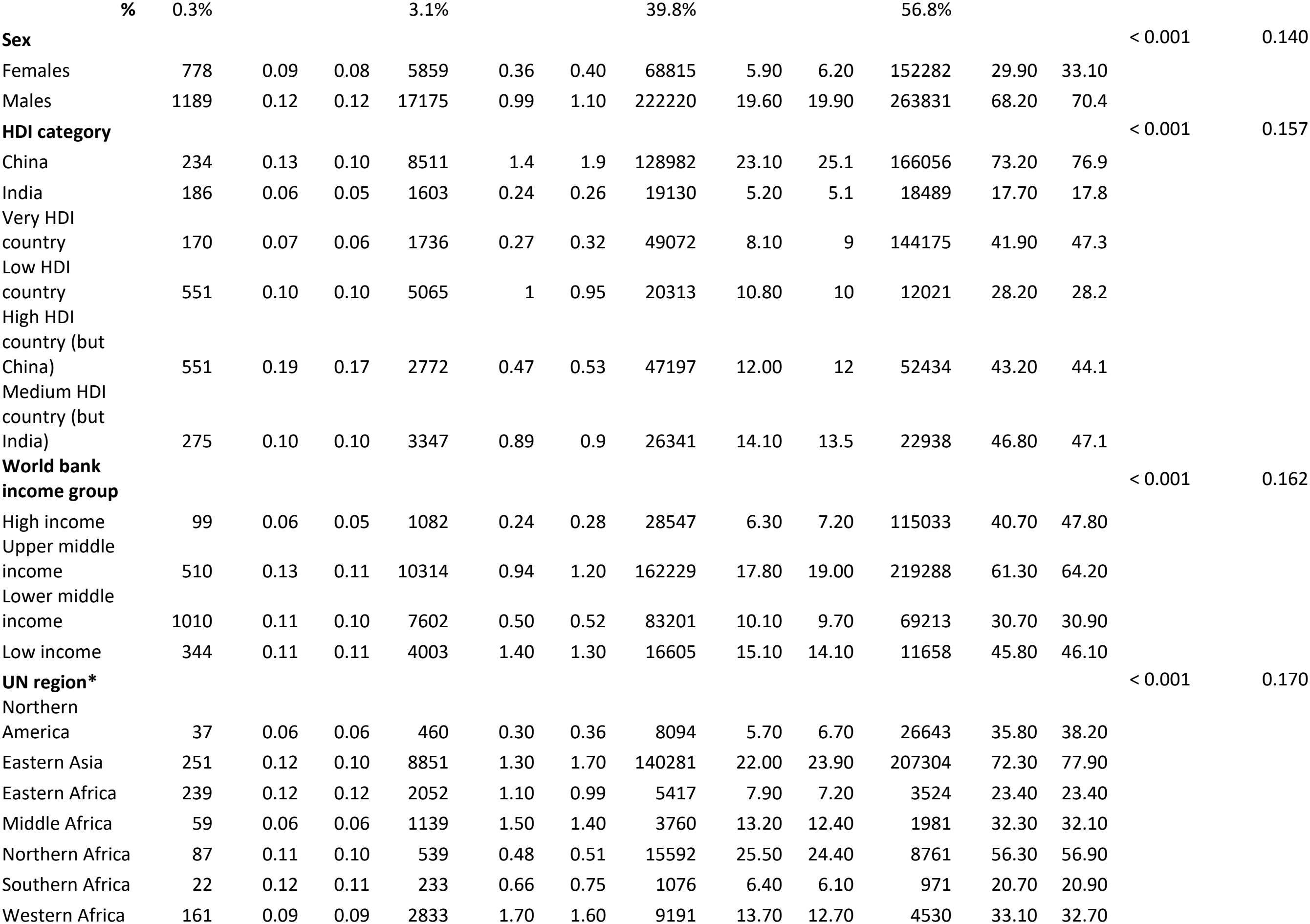
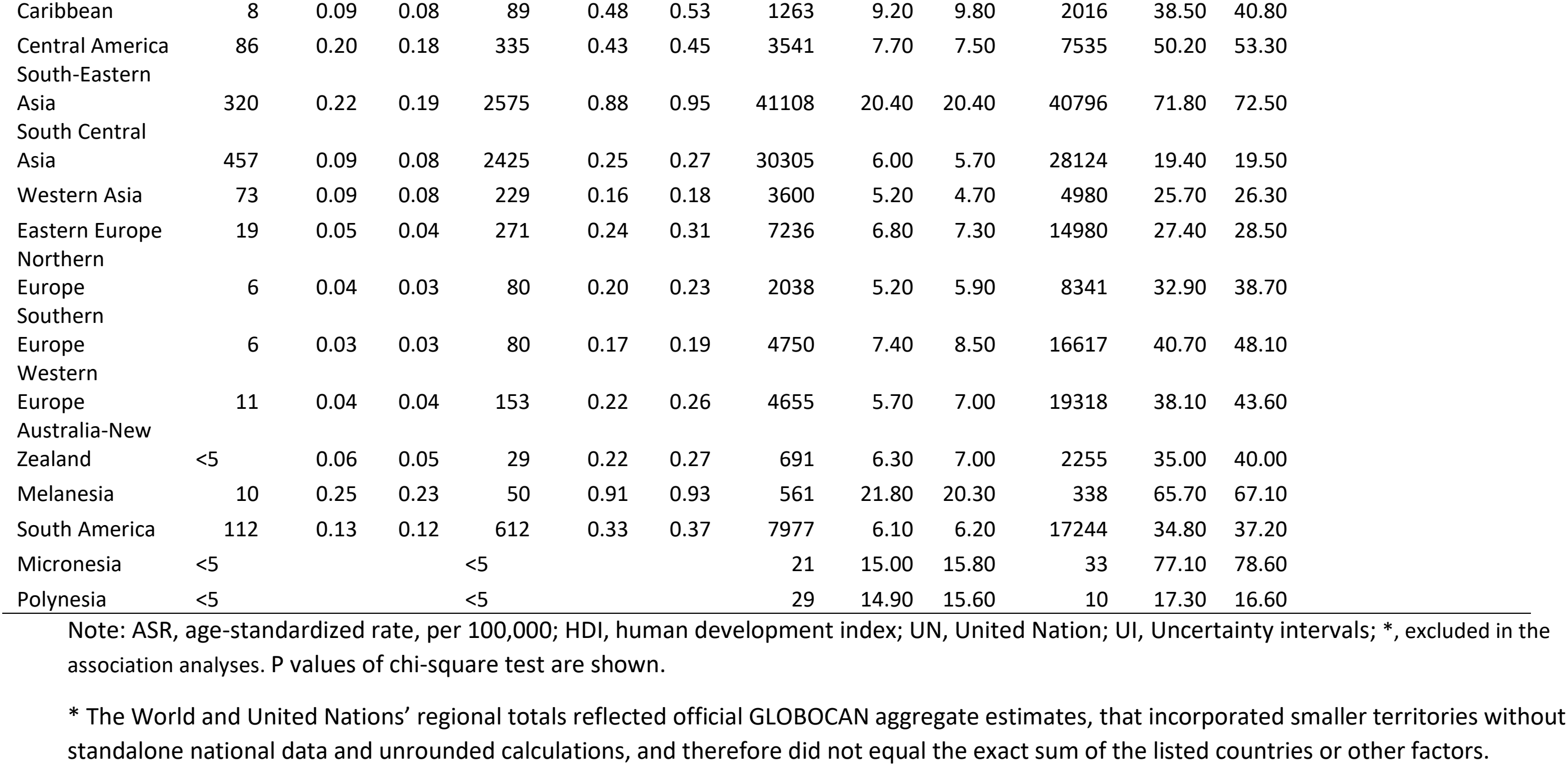
Estimated age-specific mortality of liver cancer by sex, world region, word bank group and human development index, in 2024.

Their mortality ASRs were 0.11, 0.68, 12.70 and 47.10 per 100,000, respectively.

The ASR-based MIR was 0.52 in the 0-14 years group, 0.74 in the 15-39 years group, 0.81 in the 40-64 years group and 0.91 in the 65+ years group.

HDI category, World Bank Income group and UN region were each associated with age-specific new cases of LC (*P*<0.001 for all) with strong effects (Cramer’s V= 0.159, 0.155 and 0.168, respectively, **Table 3 and Supplementary Table 2**), while Sex was moderately associated with them (Cramer’s V=0.134). HDI category, World Bank Income group and UN region were also each associated with age-specific deaths related to LC (*P*<0.001 for all) with strong effects (Cramer’s V=0.157, 0.162 and 0.170, respectively, **Table 4 and Supplementary Table 2**), but Sex was moderately associated with them (Cramer’s V=0.140).

The correlations of HDI with incidence and mortality ASRs varied by age group (**Figure 1 and Supplementary Table 3**). In the 0-14 years group, HDI correlated with increased incidence ASR (r=0.217, *P*=0.012), but not with mortality ASR (r=-0.045, *P*=0.62). In the 15-39 and 40-64 years groups, HDI correlated with decreased incidence ASR (r=-0.584 and -0.260, respectively, *P*<0.001 for both), as well as decreased mortality ASR (r=-0.590 and -0.326, respectively, *P*<0.001 for both). However, in the 65+ year group, it did not correlate with either incidence (r=-0.048, *P*=0.52) or mortality ASR (r=-0.078, *P*=0.30).

**Figure 1.**
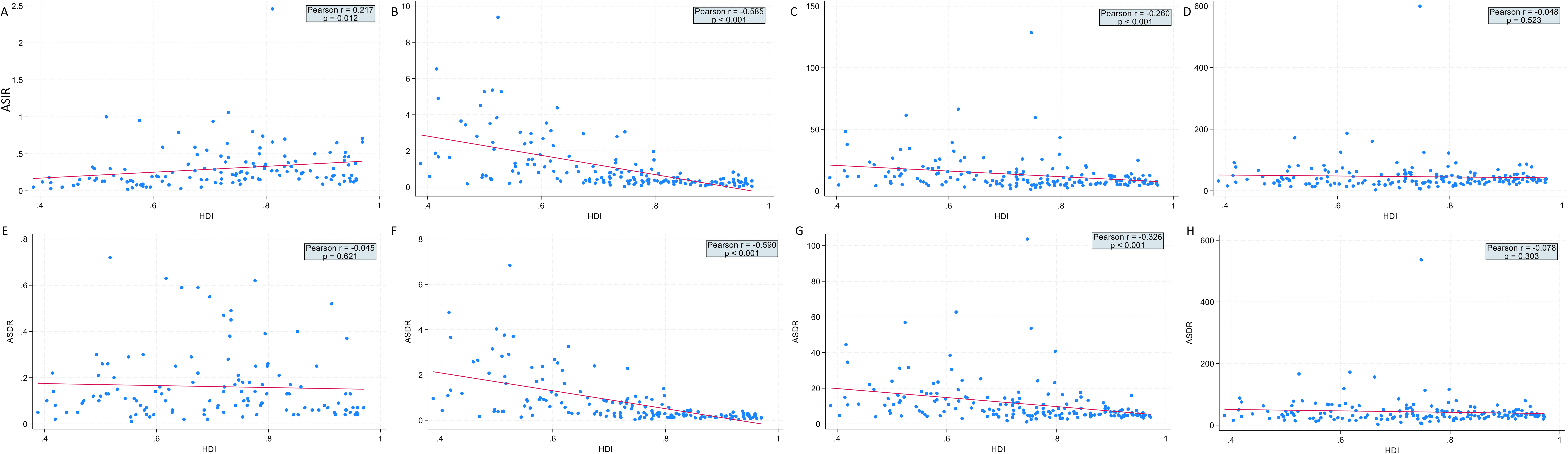
Correlations of HDI with age-standardized incidence and mortality of liver cancer by age group. Human development index (HDI) was correlated with age-standardized incidence rate (ASIR) of liver cancer in children (0-14 years, **A**). HDI was inversely correlated with ASIR of liver cancer in adolescent and young adults (15-39 years, **B**) and middle-age adults (40-64 years, **C**), but not correlated with ASIR in older adults (65+ years, **D**). HDI was not correlated with age-standardized mortality rate (ASMR) of liver cancer in children (**E**) or older adults (**H**). However, it was inversely correlated with ASMR in adolescent and young adults (**F**) and middle-age adults (**G**). Correlation coefficient (r) and *P* values of Student’s *t* test are shown.

The correlations of GNI with incidence and mortality ASRs also varied by age group, but slightly differed from those of HDI (**Figure 2 and Supplementary Table 3**). In the 0-14 years group, GNI did not correlate with incidence (r=0.123, *P*=0.16) or mortality ASR (r= -0.094, *P*=0.30). In the 15-39 and 40-64 years groups, GNI correlated with decreased incidence ASR (r= -0.406, *P*<0.001 and -0.210, *P*=0.005, respectively), as well as decreased mortality ASR (r= -0.416 and - 0.270, respectively, *P*<0.001 for both). However, in the 65+ year group, it did not correlate with either incidence (r= -0.043, *P*=0.57) or mortality ASR (r= -0.072, *P*=0.35).

**Figure 2.**
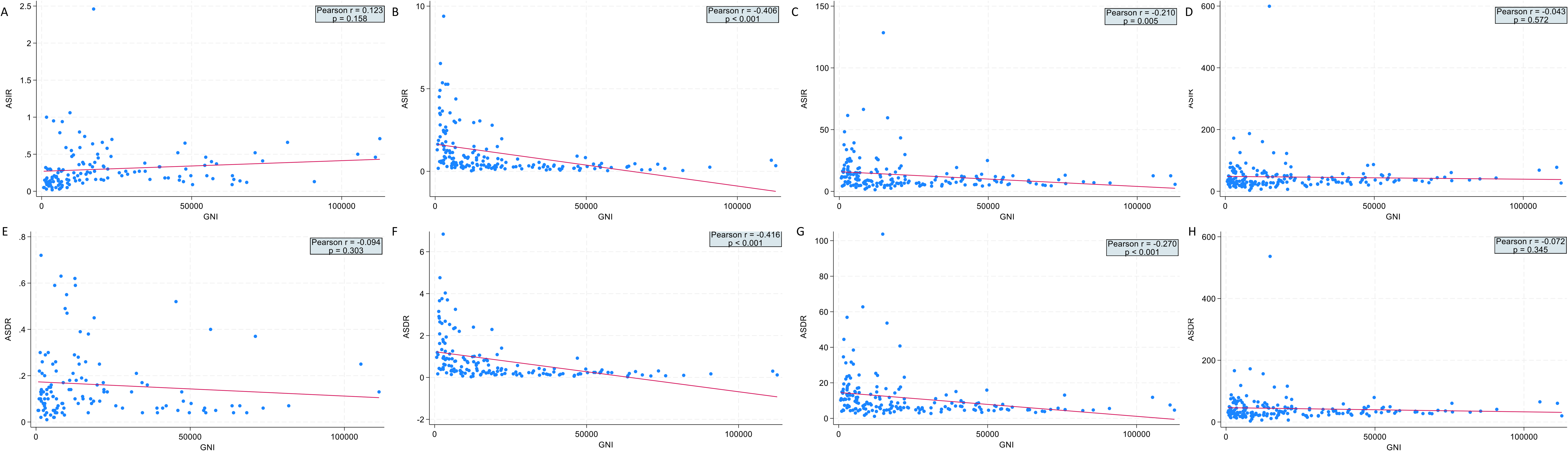
Correlations of GNI with age-standardized incidence and mortality of liver cancer by age group. Gross National Income (GNI) was not correlated with age-standardized incidence rate (ASIR) of liver cancer in children (0-14 years, **A**) or older adults (65+ years, **D**). However, it was inversely correlated with ASIR of liver cancer in adolescent and young adults (15-39 years, **B**) and middle-age adults (40-64 years, **C**). GNI was not correlated with age-standardized mortality rate (ASMR) of liver cancer in children (**E**) or older adults (**H**). However, it was inversely correlated with ASMR in adolescent and young adults (**F**) and middle-age adults (**G**). Correlation coefficient (r) and *P* values of Student’s *t* test are shown.

Sensitivity analyses using Spearman correlation confirmed the above findings, except the identified association of GNI with incidence ASR in children that was statistically insignificant in the Student’s *t* test. Sensitivity analyses showed that the Spearman’s coefficients of HDI with LC incidence ASR were 0.372 (Spearman’s *P*<0.001), -0.673 (*P*<0.001), -0.673 (*P*<0.001), and 0.015 (*P*=0.85) for the 0–14, 15–39, 40–64, 65+ years groups, respectively, while those with LC mortality ASR were -0.089 (Spearman’s *P*=0.33), -0.700 (*P*<0.001), -0.467 (*P*<0.001), and - 0.043 (*P*=0.57) for the 0–14, 15–39, 40–64, 65+ years groups. Spearman’s coefficients of GNI with LC incidence ASR were 0.377 (Spearman’s *P*<0.001), -0.648 (*P*<0.001), -0.297 (*P*<0.001), and 0.030 (*P*=0.69) for the 0–14, 15–39, 40–64, 65+ years groups, respectively, while those with LC mortality ASR were -0.044 (Spearman’s *P*=0.63), -0.665 (*P*<0.001), -0.426 (*P*<0.001), and 0.027 (*P*=0.73) for the 0–14, 15–39, 40–64, 65+ years groups.

## Discussion

In this cross-sectional analysis of the GLOBOCAN database, we provide the first LC-specific global epidemiological assessment for 2024 across 186 countries and territories, as well as systematic within-country cancer rankings and four-tier age-stratified socioeconomic analyses. Worldwide, an estimated 843,045 new LC cases and 732,489 LC-related deaths occurred in 2024 (ASRs of 7.9 and 6.8 per 100,000, respectively), with an MIR of 0.86. China had the largest global share of new cases (42.03%) and deaths (41.49%). While LC ranked among the top five most common cancers in 46 countries, it ranked among the top five causes of cancer-related death in nearly twice as many nations (90 countries). Indeed, it was the leading cause of cancer-related death in 14 countries. Moreover, adults aged 65+ years accounted for the majority of new cases (53.4%), and LC-related deaths (56.8%). Finally, national HDI and GNI were inversely correlated with LC incidence and mortality in AYA and middle-aged adults (15–39 and 40–64 years), but not associated with either among older adults (65+ years). However, HDI correlated with incidence in children (0–14 years).

This study reveals some insights on the global epidemiology of LC and may help better understand and reduce LC incidence and mortality.

First, our systematic study on within-country cancer rankings reveals the "Silent Lethality" gap of LC. Prior studies examined LC rankings only in the world, region or single country. For example, LC is the fifth most common cancer in Africa in 2022, but the most common cancer by related deaths.^5^ It was ranked sixth by new cases among geriatric males and females (65+ years) in 2024, respectively, but fifth and seventh by cancer-related deaths, respectively.^6^ It was also one of the 5 most common cancer in South-East Asia and China, as shown by a study focused on adults aged 60+ years,^7^ but no specific rankings were given. By ranking LC among 34 cancers across all 186 countries, we uncover a higher ranking of mortality than incidence in some countries, including Chad, Guinea, Viet Nam, Vanuatu, China, Guam, Armenia, Nicaragua and Indonesia. Therefore, national cancer control plans cannot rely on incidence rankings alone to allocate oncology resources in these countries.

Second, our 4 life-stage stratification resolves fragmented age-specific epidemiology and age-disparity in LC incidence and mortality. Previous age-stratified studies not only focus on young and working-age adults (<50 years),^8,9^ older adults (60+/65+ years) ^6,7^, or board 3-tier groups (<15, 15–49, 50+ years),^17^ but assess incidence of LC alone and omit its mortality. By evaluating both incidence and mortality ASRs across four clinically distinct life stages (0–14, 15–39, 40–64, and 65+ years), we show a clinically meaningful divergence. The older adults (aged 65+ years) accounted for the majority of LC new cases and related deaths, and thus should be a priority for disease control and public health policy.

Third, the MIR fell steeply with national economic index, but increases with age. While the global ASR-based MIR of LC in 2024 was 0.86, unchanged from the 2022 estimate,^19^ and slightly lower than the 2020 estimates (8.7/9.5=0.92,),^20^ it was much lower in World Bank high-income countries than in the upper-middle, lower-middle and low-income groups (0.71 versus 0.85, 0.92 and 0.93). Similarly, it was also much lower in very high HDI countries than in the other HDI groups other than China (0.83 for China, 0.77 versus 0.93-0.96). This agrees with the inverse association between MIR and development reported for cancer overall in OECD countries^14^ and with the strongly inverse HDI–MIR correlation reported for all cancers among older adults.^6^ Two outliers, namely China and India, are noteworthy and justified for excluding them from the grouping. China’s MIR of 0.83 was relatively favorable despite its highest ASR (13.8 per 100,000) in the word, whereas India’s was 0.96. Because the MIR is only a crude proxy for outcomes that also reflects incomplete registration and estimation methods, these contrasts point to differences in early detection, treatment access and survival without directly measuring them.

ASR based MIR increased with age. It rose from about 0.52 at 0-14 years to 0.74 at 15-39, 0.81 at 40-64 and 0.91 at 65 years and older. Older patients are less likely to be diagnosed at an early stage or to be eligible for curative resection or transplantation because of comorbidity and cirrhosis, but we could not test this with GLOBOCAN. Earlier age-stratified studies reported incidence only,^8,17^ so this age gradient in outcomes is not visible in them. Because population ageing will further enlarge the share of older adults, LC control in aging populations will depend on surveillance of people with cirrhosis, chronic hepatitis and other etiologies,^18^ not only on primary prevention.

Fourth, the associations of national socioeconomic indicators with LC incidence and mortality differs by age. HDI and GNI were inversely correlated with incidence and mortality at 15-39 and 40-64 years, as shown here and previously among all people in 2022.^19^ This finding agrees with the higher early-onset rates in lower-HDI countries reported for 2022^17^ and with the falling incidence and mortality in younger adults reported over 1990-2021,^9,21^ which are generally attributed to hepatitis B vaccination and antiviral control. However, the lack of associations between HDI and GNI with LC epidemiology at 65+ years contrasts with the positive HDI–incidence correlation reported for all cancers in older adults.^6^ The disagreement highlights not only the unique characteristics of LC incidence as compared with all cancers in older adults, but the challenges in reducing LC related deaths in this population. On the other hand, we for the first time show the association of HDI with LC incidence in children. This finding contrasts the inverse association of HDI with LC incidence in 2022.^19^ The findings, while warranting additional confirmation, also raises the concerns on how to best reduce LC incidence in countries with high HDI.

Finally, we updated 2024 global epidemiological benchmark of LC and found stable MIR of LC. Comparing our 2024 GLOBOCAN findings with the 2022 GLOBOCAN ^19^ and 2021 Global Burden of Disease (GBD) databases^18^ benchmarks shows a slight global contraction in estimated cases (843,045 vs. 866,136 in 2022) and deaths (732,489 vs. 758,725 in 2022), alongside a marginal dip in China’s global share (42.03% of cases and 41.49% of deaths in 2024 vs. 42.45% and 41.72% in 2022).^19^ However, because the global ASR MIR remains stable at 0.86, primary prevention gains have not yet been matched by early-detection screening or curative therapy access worldwide.

Our study has several noteworthy limitations. The accuracy of IARC’s cancer estimates may vary across countries by their survey coverage, timeliness and data. Therefore, estimated uncertainty intervals are provided to capture the variation, as described for 2022 data and likely used for the 2024 data.^11^ Moreover, given the small number of new LC cases worldwide (3,847 cases), caution should be used when interpreting the association of HDI with LC incidence in children. More rigorous studies are required to confirm it. Last, the associations of a country’s HDI and GNI with LC epidemiology should be considered as macro-economic associations, rather than individual-level ones. They may be biased by data quality, registry coverage, cause-of-death coding, and others. Thus, caution should be used when interpreting and applying these associations to practice.

In conclusion, LC remains a major health issue in the world and maintained an MIR of 0.86. LC is a top 5 ranked cancer by deaths in 90 countries and by new cases in 46 countries. Specifically, it is the leading cause of cancer deaths in 14 countries, including Mongolia, Lao, Gambia, Egypt, Thailand, Cambodia, Guatemala, Niger, Senegal, Guinea-Bissau, Solomon Islands, Burkina Faso, Nicaragua, and Vanuatu. Additional resources and efforts seem needed urgently to control LC related deaths in these countries and international agencies such as the International Agency for Research on Cancer. The age disparities in the associations of countries’ HDI and GNI with LC epidemiology also warrant additional studies and suggest an age-specific strategy over the blanket one to reduce LC burden.

## Author Contributions Statement

Study conceptualization and design, ensuring the data access, accuracy and integrity (LZ), data generation (XY) and data analysis (XY and LZ) and manuscript writing (XY and LZ). Both authors contributed to the writing or revision of this article and approved the final version for publication.

## Disclosure of AI use

The authors used Gemini 4 Hydrogen by Google and Claude Sonnet 5.5 by Anthropic in November 2026 to proofread the manuscript. After using these tools, the authors reviewed and edited the content as needed and take full responsibility for the content of the published article.

## Data Availability Statement

The data sets used and/or analyzed in this study are available on the Cancer Today website (Cancer TODAY | IARC https://gco.iarc.who.int/today Data version: GLOBOCAN 2024 - 08.07.2026)

## Compliance with ethical standards

This exempt study using publicly available de-identified data did not require an IRB review.

