## Supplementary tables for "Global Liver Cancer Incidence and Mortality in 2024: National Rankings and Age-Specific Patterns"

### Supplementary Table 1. Within country rankings by estimated new cases and deaths of liver cancer in all countries, in 2024.

| Ranking | Country | New cases | 95% UI low | 95% UI high | ASR (World) | Crude rate | Cumu-lative risk | Ranking | Country | Related deaths | 95% UI low | 95% UI high | ASR (World) | Crude rate | Cumu-lative risk |
|---|---|---|---|---|---|---|---|---|---|---|---|---|---|---|---|
| 1 | Mongolia | 2230 | 1987 | 2503 | 75.3 | 64.2 | 8.4 | 1 | Mongolia | 1867 | 1697 | 2054 | 63.9 | 53.7 | 7.2 |
| 1 | The Republic of the Gambia | 503 | 281 | 901 | 31 | 18.2 | 3.5 | 1 | Lao People's Democratic Republic | 1711 | 1510 | 1938 | 28.8 | 22 | 3.4 |
| 1 | Lao People's Democratic Republic | 1861 | 1643 | 2108 | 31 | 24 | 3.7 | 1 | The Republic of the Gambia | 450 | 248 | 816 | 28.4 | 16.3 | 3.2 |
| 1 | Thailand | 26276 | 24446 | 28244 | 20.1 | 36.7 | 2.4 | 1 | Egypt | 21018 | 17007 | 25975 | 21.7 | 18 | 2.6 |
| 1 | Cambodia | 3032 | 2631 | 3494 | 19.1 | 17.2 | 2.4 | 1 | Thailand | 24705 | 22736 | 26844 | 18.8 | 34.5 | 2.3 |
| 2 | Egypt | 23287 | 19215 | 28222 | 24 | 20 | 2.9 | 1 | Cambodia | 2909 | 2525 | 3352 | 18.4 | 16.5 | 2.3 |
| 2 | Korea, Democratic People's Republic of | 8912 | 7625 | 10416 | 21.1 | 33.6 | 2.5 | 1 | Guatemala | 2289 | 1953 | 2682 | 17.7 | 12.4 | 2 |
| 2 | Guatemala | 2400 | 1977 | 2914 | 18.5 | 13 | 2.1 | 1 | Niger | 2000 | 1532 | 2611 | 15.3 | 7.4 | 1.8 |
| 2 | Niger | 2230 | 1718 | 2894 | 16.7 | 8.3 | 2 | 1 | Senegal | 1705 | 941 | 3089 | 14.9 | 9.2 | 1.7 |
| 2 | Myanmar | 8874 | 5662 | 13908 | 14.7 | 16.3 | 1.7 | 1 | Guinea-Bissau | 191 | 105 | 346 | 14.7 | 8.7 | 1.7 |
| 2 | Burkina Faso | 1501 | 1254 | 1797 | 11.9 | 6.4 | 1.4 | 1 | Solomon Islands | 57 | 42 | 77 | 10.9 | 7 | 1.1 |
| 3 | Senegal | 1926 | 1063 | 3489 | 16.3 | 10.4 | 1.8 | 1 | Burkina Faso | 1325 | 1102 | 1593 | 10.9 | 5.6 | 1.3 |
| 3 | Guinea-Bissau | 215 | 119 | 390 | 15.9 | 9.8 | 1.8 | 1 | Nicaragua | 568 | 440 | 733 | 9.9 | 8.2 | 1.1 |
| 3 | Ghana | 2975 | 2327 | 3804 | 11.7 | 8.6 | 1.2 | 1 | Vanuatu | 21 | 15 | 29 | 9.5 | 6.4 | 1.1 |
| 3 | Equatorial Guinea | 104 | 55 | 195 | 7.4 | 5.5 | 0.78 | 2 | Korea, Democratic People's Republic of | 8432 | 7215 | 9855 | 19.8 | 31.8 | 2.4 |
| 4 | Chad | 2064 | 1394 | 3056 | 20.9 | 10.2 | 2.3 | 2 | Chad | 1821 | 1143 | 2902 | 19.1 | 9 | 2.2 |
| 4 | Guinea | 1085 | 720 | 1635 | 11.7 | 7.4 | 1.2 | 2 | Myanmar | 8156 | 5126 | 12977 | 13.5 | 15 | 1.6 |
| 4 | Viet Nam | 14591 | 12750 | 16698 | 11.5 | 14.5 | 1.4 | 2 | China | 303783 | 299412 | 308218 | 11.5 | 21.6 | 1.3 |

| | | | | | | | | | | | | | | | |
|---|---|---|---|---|---|---|---|---|---|---|---|---|---|---|---|
| 4 | Vanuatu | 25 | 18 | 34 | 11.1 | 7.6 | 1.2 | 2 | Viet Nam | 13664 | 11700 | 15957 | 10.8 | 13.5 | 1.3 |
| 4 | Sierra Leone | 542 | 272 | 1079 | 9.8 | 6.3 | 1.1 | 2 | Guinea | 959 | 588 | 1565 | 10.7 | 6.5 | 1.2 |
| 4 | Côte d'Ivoire | 1696 | 1440 | 1998 | 9.1 | 5.3 | 0.95 | 2 | Ghana | 2640 | 2054 | 3394 | 10.6 | 7.7 | 1.2 |
| 4 | Liberia | 315 | 174 | 571 | 8.8 | 5.6 | 0.93 | 2 | Korea, Republic of | 12763 | 12184 | 13370 | 9.7 | 24.7 | 1.1 |
| 4 | Congo, Republic of | 352 | 221 | 560 | 8.7 | 5.6 | 0.89 | 2 | Guam | 26 | 23 | 29 | 9.4 | 15.5 | 1.1 |
| 4 | Mauritania | 260 | 131 | 518 | 8.5 | 5 | 0.94 | 2 | Sierra Leone | 483 | 243 | 962 | 9 | 5.6 | 1 |
| 4 | Central African Republic | 175 | 98 | 312 | 8.3 | 3.3 | 0.95 | 2 | Sudan | 2289 | 1331 | 3936 | 8.6 | 4.5 | 0.97 |
| 4 | Togo | 499 | 275 | 904 | 8.3 | 5.2 | 0.95 | 2 | Equatorial Guinea | 96 | 51 | 180 | 6.9 | 5.1 | 0.74 |
| 4 | Gabon | 137 | 81 | 232 | 7.3 | 5.4 | 0.77 | 2 | Gabon | 125 | 67 | 235 | 6.8 | 4.9 | 0.73 |
| 4 | Nepal | 1623 | 1012 | 2604 | 6.1 | 5.5 | 0.73 | 2 | Oman | 169 | 91 | 314 | 5.9 | 3.2 | 0.76 |
| 4 | Sao Tome and Principe | 8 | 4 | 15 | 5.4 | 3.4 | 0.68 | 2 | Djibouti | 54 | 29 | 101 | 5.8 | 4.6 | 0.74 |
| 5 | China | 354143 | 349756 | 358585 | 13.8 | 25.2 | 1.6 | 3 | Papua New Guinea | 773 | 444 | 1345 | 10.8 | 7.3 | 1.4 |
| 5 | Guam | 33 | 29 | 37 | 12.3 | 19.7 | 1.5 | 3 | Haiti | 864 | 561 | 1331 | 9.9 | 7.3 | 1.2 |
| 5 | Armenia | 581 | 435 | 775 | 11.3 | 19.5 | 1.3 | 3 | Armenia | 510 | 405 | 642 | 9.7 | 17.2 | 1.1 |
| 5 | Nicaragua | 614 | 443 | 851 | 10.7 | 8.9 | 1.2 | 3 | Fiji | 76 | 47 | 124 | 8.2 | 8.2 | 0.95 |
| 5 | Singapore | 936 | 768 | 1141 | 9 | 16.1 | 1 | 3 | Liberia | 283 | 156 | 513 | 8.1 | 5 | 0.87 |
| 5 | Sudan | 2424 | 1427 | 4119 | 9 | 4.8 | 1 | 3 | Congo, Republic of | 313 | 179 | 548 | 8 | 4.9 | 0.84 |
| 5 | Philippines | 8638 | 8149 | 9156 | 8.9 | 7.5 | 1 | 3 | Central African Republic | 158 | 89 | 282 | 7.7 | 3 | 0.9 |
| 5 | Mozambique | 1616 | 952 | 2743 | 8 | 4.7 | 0.84 | 3 | Togo | 450 | 248 | 815 | 7.6 | 4.7 | 0.89 |
| 5 | Indonesia | 24489 | 22406 | 26765 | 7.9 | 8.6 | 0.92 | 3 | Bolivia (Plurinational State of) | 803 | 543 | 1187 | 7.4 | 6.5 | 0.74 |
| 5 | Benin | 561 | 339 | 928 | 6.7 | 3.9 | 0.78 | 3 | Indonesia | 22642 | 20676 | 24795 | 7.3 | 8 | 0.86 |
| 5 | Congo, Democratic Republic of | 3606 | 2015 | 6452 | 6.2 | 3.3 | 0.7 | 3 | New Caledonia | 32 | 23 | 45 | 7.3 | 10.9 | 0.95 |
| 5 | Malaysia | 2367 | 1319 | 4246 | 6.2 | 6.7 | 0.74 | 3 | Kyrgyzstan | 409 | 319 | 525 | 6.6 | 5.7 | 0.82 |

| | | | | | | | | | | | | | | | | |
|---|---|---|---|---|---|---|---|---|---|---|---|---|---|---|---|---|
| 5 | Djibouti | 54 | 29 | 101 | 5.8 | 4.6 | 0.74 | | 3 | Singapore | 693 | 565 | 850 | 6.3 | 11.9 | 0.67 |
| 5 | Eritrea | 129 | 69 | 241 | 5.7 | 3.7 | 0.71 | | 3 | Benin | 511 | 283 | 923 | 6.2 | 3.5 | 0.69 |
| 5 | Mali | 665 | 395 | 1120 | 5.6 | 2.7 | 0.58 | | 3 | El Salvador | 418 | 323 | 542 | 5.7 | 6.6 | 0.61 |
| 5 | South Sudan | 393 | 195 | 792 | 5.5 | 3.3 | 0.63 | | 3 | Nepal | 1504 | 937 | 2413 | 5.6 | 5.1 | 0.68 |
| 5 | Nigeria | 3783 | 2748 | 5208 | 2.8 | 1.6 | 0.31 | | 3 | Eritrea | 121 | 65 | 226 | 5.4 | 3.4 | 0.66 |
| 6 | Papua New Guinea | 897 | 538 | 1496 | 12.7 | 8.5 | 1.5 | | 3 | Sao Tome and Principe | 8 | 4 | 15 | 5.4 | 3.4 | 0.68 |
| 6 | Solomon Islands | 60 | 44 | 82 | 11.3 | 7.3 | 1.3 | | 3 | Comoros | 35 | 19 | 63 | 5.3 | 4 | 0.6 |
| 6 | Fiji | 104 | 77 | 141 | 11.2 | 11.2 | 1.3 | | 3 | Madagascar | 1064 | 590 | 1920 | 5.2 | 3.3 | 0.56 |
| 6 | Haiti | 937 | 605 | 1451 | 10.6 | 8 | 1.3 | | 3 | Pakistan | 6619 | 5572 | 7863 | 4 | 2.6 | 0.49 |
| 6 | Rwanda | 761 | 432 | 1340 | 8.8 | 5.3 | 0.97 | | 3 | Azerbaijan | 466 | 349 | 622 | 3.6 | 4.5 | 0.44 |
| 6 | Belize | 29 | 13 | 63 | 8.7 | 7 | 0.97 | | 4 | Timor-Leste | 87 | 79 | 95 | 8.4 | 6.2 | 0.99 |
| 6 | New Caledonia | 37 | 22 | 63 | 8.7 | 12.6 | 1.2 | | 4 | Côte d'Ivoire | 1515 | 1282 | 1791 | 8.3 | 4.7 | 0.89 |
| 6 | Timor-Leste | 87 | 79 | 95 | 8.4 | 6.2 | 0.99 | | 4 | Philippines | 7969 | 7599 | 8357 | 8.3 | 6.9 | 0.93 |
| 6 | Bolivia (Plurinational State of) | 880 | 593 | 1307 | 8.2 | 7.1 | 0.84 | | 4 | Romania | 3410 | 2935 | 3962 | 8 | 17.9 | 1 |
| 6 | Botswana | 135 | 82 | 223 | 7.8 | 5.4 | 0.79 | | 4 | Mauritania | 234 | 118 | 466 | 7.8 | 4.5 | 0.88 |
| 6 | Samoa | 14 | 12 | 16 | 7.5 | 6.4 | 1 | | 4 | Brunei Darussalam | 37 | 16 | 83 | 7.5 | 8 | 1.1 |
| 6 | Kyrgyzstan | 434 | 321 | 587 | 6.9 | 6 | 0.86 | | 4 | Mozambique | 1363 | 756 | 2459 | 7.1 | 3.9 | 0.76 |
| 6 | Suriname | 47 | 22 | 98 | 6.5 | 7.4 | 0.64 | | 4 | Botswana | 104 | 62 | 174 | 6.1 | 4.1 | 0.64 |
| 6 | Oman | 186 | 110 | 314 | 6.4 | 3.5 | 0.83 | | 4 | Samoa | 11 | 10 | 12 | 5.9 | 5.1 | 0.78 |
| 6 | Burundi | 422 | 214 | 833 | 6.2 | 3 | 0.69 | | 4 | Malaysia | 2226 | 1169 | 4239 | 5.8 | 6.3 | 0.7 |
| 6 | El Salvador | 446 | 332 | 599 | 6.1 | 7 | 0.65 | | 4 | Congo, Democratic Republic of | 3251 | 1817 | 5817 | 5.7 | 3 | 0.65 |
| 6 | Madagascar | 1227 | 680 | 2214 | 5.8 | 3.8 | 0.61 | | 4 | Bahrain | 58 | 30 | 111 | 5.1 | 3.6 | 0.66 |
| 6 | Comoros | 35 | 19 | 63 | 5.3 | 4 | 0.6 | | 4 | Mali | 593 | 327 | 1074 | 5.1 | 2.4 | 0.55 |
| 6 | Bhutan | 38 | 19 | 75 | 4.9 | 4.8 | 0.57 | | 4 | South Sudan | 361 | 179 | 727 | 5.1 | 3 | 0.6 |
| 6 | Tanzania, United Republic of | 1250 | 842 | 1856 | 3.2 | 1.8 | 0.34 | | 4 | Ecuador | 1077 | 894 | 1298 | 4.9 | 5.9 | 0.48 |

| | | | | | | | | | | | | | | | |
|---|---|---|---|---|---|---|---|---|---|---|---|---|---|---|---|
| 7 | Korea, Republic of | 15166 | 13961 | 16475 | 12.7 | 29.3 | 1.5 | 4 | Mexico | 7254 | 6785 | 7755 | 4.7 | 5.5 | 0.53 |
| 7 | Brunei Darussalam | 37 | 19 | 73 | 7.5 | 8 | 1.1 | 4 | Saudi Arabia | 672 | 568 | 796 | 3.6 | 2 | 0.45 |
| 7 | Dominican Republic | 897 | 659 | 1220 | 7.2 | 7.9 | 0.82 | 4 | Ethiopia | 2143 | 1171 | 3923 | 2.9 | 1.6 | 0.34 |
| 7 | Uganda | 1649 | 1091 | 2491 | 6.7 | 3.3 | 0.73 | 5 | Rwanda | 693 | 351 | 1367 | 8.2 | 4.9 | 0.91 |
| 7 | Costa Rica | 440 | 320 | 606 | 5.4 | 8.6 | 0.61 | 5 | Georgia | 512 | 410 | 640 | 7.7 | 13.5 | 0.92 |
| 7 | France, La Réunion | 92 | 55 | 153 | 5.2 | 10.5 | 0.66 | 5 | Qatar | 93 | 44 | 195 | 7.6 | 3.1 | 0.86 |
| 7 | Mexico | 7560 | 6895 | 8289 | 4.9 | 5.8 | 0.55 | 5 | Republic of Moldova | 414 | 329 | 521 | 7.5 | 13.6 | 0.93 |
| 7 | Eswatini | 39 | 23 | 67 | 4.4 | 3.1 | 0.42 | 5 | Belize | 21 | 11 | 40 | 6.7 | 5 | 0.82 |
| 7 | Azerbaijan | 519 | 376 | 716 | 4 | 5 | 0.48 | 5 | Dominican Republic | 819 | 614 | 1093 | 6.5 | 7.2 | 0.75 |
| 7 | Lesotho | 62 | 32 | 122 | 4 | 2.7 | 0.43 | 5 | Uganda | 1438 | 885 | 2335 | 6.1 | 2.9 | 0.68 |
| 7 | Ethiopia | 2346 | 1395 | 3946 | 3.1 | 1.8 | 0.36 | 5 | Burundi | 379 | 192 | 748 | 5.8 | 2.7 | 0.65 |
| 7 | Cameroon | 503 | 307 | 823 | 3 | 1.7 | 0.34 | 5 | France (metropolitan) | 10443 | 9833 | 11091 | 5.6 | 15.7 | 0.66 |
| 8 | Japan | 44878 | 43751 | 46034 | 9.6 | 36.3 | 1.1 | 5 | Puerto Rico | 461 | 346 | 615 | 5.3 | 14.2 | 0.64 |
| 8 | Romania | 3637 | 2471 | 5353 | 9.1 | 19.1 | 1.1 | 5 | Italy | 9870 | 9395 | 10369 | 5 | 16.6 | 0.57 |
| 8 | Zimbabwe | 842 | 550 | 1288 | 9.1 | 5.1 | 0.94 | 5 | Japan | 29842 | 29014 | 30694 | 4.9 | 24.1 | 0.49 |
| 8 | Bosnia Herzegovina | 520 | 343 | 788 | 6.4 | 16.4 | 0.81 | 5 | Bhutan | 36 | 16 | 79 | 4.7 | 4.6 | 0.55 |
| 8 | Guyana | 48 | 24 | 94 | 5.8 | 5.8 | 0.61 | 5 | Costa Rica | 403 | 322 | 504 | 4.6 | 7.9 | 0.52 |
| 8 | Ecuador | 1155 | 914 | 1460 | 5.2 | 6.4 | 0.51 | 5 | Turkmenistan | 287 | 200 | 412 | 4.6 | 3.8 | 0.57 |
| 8 | Turkmenistan | 303 | 203 | 453 | 4.8 | 4 | 0.59 | 5 | Eswatini | 37 | 19 | 73 | 4.2 | 3 | 0.41 |
| 8 | Tajikistan | 318 | 233 | 433 | 4.5 | 3 | 0.49 | 5 | Tajikistan | 284 | 218 | 370 | 4.1 | 2.7 | 0.45 |
| 8 | Angola | 834 | 605 | 1150 | 3.9 | 2.2 | 0.4 | 5 | Lesotho | 56 | 29 | 110 | 3.7 | 2.4 | 0.4 |
| 8 | Zambia | 378 | 253 | 564 | 3.9 | 1.8 | 0.44 | 5 | Angola | 735 | 505 | 1070 | 3.6 | 1.9 | 0.38 |
| 8 | Malawi | 515 | 278 | 954 | 3.3 | 2.4 | 0.3 | 5 | Cameroon | 432 | 261 | 715 | 2.7 | 1.5 | 0.31 |
| 8 | Cape Verde | 10 | 4 | 22 | 2 | 1.9 | 0.22 | 5 | Nigeria | 3366 | 2428 | 4667 | 2.6 | 1.5 | 0.29 |
| 9 | Republic of Moldova | 433 | 392 | 479 | 8 | 14.3 | 0.98 | 6 | Suriname | 44 | 23 | 82 | 6 | 6.9 | 0.6 |

| | | | | | | | | | | | | | | | |
|---|---|---|---|---|---|---|---|---|---|---|---|---|---|---|---|
| 9 | French Guyana | 16 | 7 | 37 | 5 | 5.2 | 0.59 | 6 | Bosnia Herzegovina | 476 | 386 | 587 | 5.6 | 15 | 0.71 |
| 9 | Chile | 1842 | 1532 | 2215 | 4.9 | 9.3 | 0.57 | 6 | Guyana | 46 | 26 | 81 | 5.5 | 5.5 | 0.6 |
| 9 | Uzbekistan | 1507 | 1098 | 2068 | 4.6 | 4.1 | 0.58 | 6 | Peru | 2370 | 2151 | 2611 | 5.4 | 6.9 | 0.59 |
| 9 | Afghanistan | 822 | 550 | 1229 | 4.2 | 1.9 | 0.49 | 6 | Slovenia | 312 | 237 | 411 | 5.4 | 14.7 | 0.65 |
| 9 | Pakistan | 6952 | 5874 | 8228 | 4.2 | 2.8 | 0.51 | 6 | French Polynesia | 19 | 9 | 42 | 4.9 | 6.7 | 0.57 |
| 9 | Maldives | 16 | 11 | 22 | 3.8 | 3 | 0.51 | 6 | Greece | 1577 | 1401 | 1775 | 4.7 | 15.7 | 0.51 |
| 10 | Georgia | 588 | 456 | 758 | 9.1 | 15.4 | 1.1 | 6 | Spain | 5938 | 5571 | 6329 | 4.5 | 12.4 | 0.53 |
| 10 | Italy | 12106 | 11469 | 12779 | 6.9 | 20.4 | 0.82 | 6 | Uzbekistan | 1437 | 1134 | 1820 | 4.4 | 4 | 0.56 |
| 10 | Peru | 2540 | 1978 | 3261 | 5.9 | 7.4 | 0.64 | 6 | Australia | 2603 | 2364 | 2866 | 4.2 | 9.7 | 0.48 |
| 10 | Portugal | 1541 | 1015 | 2339 | 5.8 | 14.8 | 0.7 | 6 | United States of America | 31269 | 30216 | 32359 | 4.1 | 9.1 | 0.51 |
| 10 | North Macedonia | 223 | 187 | 265 | 5.7 | 12.2 | 0.7 | 6 | Canada | 3953 | 3673 | 4255 | 3.9 | 10 | 0.45 |
| 10 | French Polynesia | 22 | 12 | 41 | 5.6 | 7.8 | 0.65 | 6 | Belgium | 1225 | 1067 | 1406 | 3.8 | 10.4 | 0.44 |
| 10 | Puerto Rico | 496 | 393 | 626 | 5.6 | 15.3 | 0.69 | 6 | Maldives | 16 | 11 | 22 | 3.8 | 3 | 0.51 |
| 10 | Brazil | 14856 | 12572 | 17556 | 4.7 | 7 | 0.52 | 6 | Finland | 619 | 515 | 744 | 3.6 | 11 | 0.43 |
| 10 | Luxembourg | 63 | 56 | 71 | 4.6 | 9.4 | 0.57 | 6 | Luxembourg | 53 | 32 | 87 | 3.6 | 7.9 | 0.43 |
| 10 | Libya | 282 | 174 | 457 | 4.5 | 3.8 | 0.55 | 6 | Kuwait | 111 | 66 | 186 | 3.4 | 2.3 | 0.37 |
| 10 | Panama | 251 | 172 | 367 | 4.1 | 5.6 | 0.42 | 6 | Switzerland | 817 | 689 | 969 | 3.4 | 9.2 | 0.4 |
| 10 | France, Guadeloupe | 34 | 17 | 69 | 3.9 | 9.1 | 0.46 | 6 | Bangladesh | 5234 | 3309 | 8278 | 3.3 | 3 | 0.4 |
| 10 | Namibia | 78 | 42 | 145 | 3.8 | 2.6 | 0.43 | 6 | Malawi | 421 | 215 | 825 | 2.9 | 1.9 | 0.28 |
| 10 | Bangladesh | 5619 | 3553 | 8887 | 3.6 | 3.2 | 0.42 | 6 | Sweden | 844 | 719 | 991 | 2.9 | 8 | 0.33 |
| 10 | Kuwait | 117 | 77 | 178 | 3.6 | 2.4 | 0.41 | 6 | Tanzania, United Republic of | 1105 | 694 | 1759 | 2.9 | 1.6 | 0.32 |
| 10 | South Africa | 2226 | 1974 | 2510 | 3.5 | 3.5 | 0.41 | 6 | Iceland | 26 | 15 | 45 | 2.8 | 6.6 | 0.27 |
| 10 | India | 42037 | 39145 | 45143 | 2.8 | 2.9 | 0.35 | 6 | India | 39408 | 38307 | 40541 | 2.7 | 2.7 | 0.33 |
| 10 | Somalia | 236 | 117 | 475 | 2.6 | 1.2 | 0.3 | 7 | Zimbabwe | 766 | 460 | 1276 | 8.4 | 4.6 | 0.89 |
| 11 | France (metropolitan) | 11681 | 10231 | 13336 | 6.9 | 17.6 | 0.83 | 7 | North Macedonia | 214 | 142 | 323 | 5.3 | 11.7 | 0.66 |

| | | | | | | | | | | | | | | | | |
|---|---|---|---|---|---|---|---|---|---|---|---|---|---|---|---|---|
| 11 | Spain | 6725 | 5812 | 7782 | 5.9 | 14 | 0.7 | | 7 | Portugal | 1483 | 1293 | 1701 | 5.1 | 14.2 | 0.61 |
| 11 | Greece | 1713 | 1623 | 1808 | 5.4 | 17.1 | 0.6 | | 7 | Chile | 1741 | 1502 | 2018 | 4.5 | 8.8 | 0.53 |
| 11 | Belgium | 1349 | 1145 | 1589 | 5 | 11.5 | 0.63 | | 7 | Brazil | 13618 | 13050 | 14211 | 4.3 | 6.4 | 0.49 |
| 11 | Honduras | 368 | 212 | 637 | 4.6 | 3.4 | 0.54 | | 7 | Ireland | 497 | 402 | 614 | 4.3 | 9.5 | 0.49 |
| 11 | Saudi Arabia | 770 | 676 | 877 | 4 | 2.3 | 0.51 | | 7 | Montenegro | 63 | 34 | 115 | 4.3 | 9.9 | 0.49 |
| 11 | Kazakhstan | 851 | 691 | 1048 | 3.6 | 4.1 | 0.45 | | 7 | France, La Réunion | 77 | 46 | 129 | 4.2 | 8.8 | 0.52 |
| 12 | Qatar | 100 | 53 | 189 | 8.1 | 3.3 | 0.93 | | 7 | Afghanistan | 752 | 503 | 1124 | 4 | 1.8 | 0.47 |
| 12 | Bahrain | 64 | 35 | 119 | 5.5 | 4 | 0.7 | | 7 | Libya | 250 | 146 | 428 | 4 | 3.4 | 0.49 |
| 12 | Austria | 1040 | 893 | 1212 | 4.6 | 11.4 | 0.58 | | 7 | United Arab Emirates | 173 | 90 | 333 | 4 | 1.6 | 0.54 |
| 12 | Bulgaria | 725 | 593 | 886 | 4.6 | 10.7 | 0.56 | | 7 | Slovakia | 503 | 405 | 624 | 3.9 | 9.1 | 0.49 |
| 12 | Sweden | 971 | 835 | 1130 | 4 | 9.2 | 0.51 | | 7 | Russian Federation | 10994 | 10478 | 11536 | 3.8 | 7.6 | 0.45 |
| 12 | Iceland | 33 | 18 | 62 | 3.9 | 8.4 | 0.46 | | 7 | United Kingdom | 6976 | 6503 | 7483 | 3.8 | 10.1 | 0.43 |
| 12 | Sri Lanka | 1267 | 764 | 2101 | 3.8 | 5.5 | 0.46 | | 7 | Zambia | 337 | 210 | 540 | 3.6 | 1.6 | 0.42 |
| 12 | Colombia | 2636 | 1879 | 3698 | 3.7 | 5 | 0.42 | | 7 | Denmark | 568 | 467 | 691 | 3.5 | 9.5 | 0.44 |
| 12 | Iran, Islamic Republic of | 3606 | 3300 | 3940 | 3.4 | 3.9 | 0.38 | | 7 | French Guyana | 11 | 5 | 23 | 3.5 | 3.6 | 0.46 |
| 12 | Albania | 177 | 146 | 215 | 3.3 | 6.3 | 0.4 | | 7 | Colombia | 2454 | 2221 | 2712 | 3.4 | 4.6 | 0.35 |
| 12 | France, Martinique | 29 | 15 | 56 | 2.8 | 8.5 | 0.33 | | 7 | Panama | 213 | 155 | 293 | 3.4 | 4.7 | 0.36 |
| 12 | Bahamas | 19 | 8 | 47 | 2.7 | 4.7 | 0.33 | | 7 | Malta | 43 | 24 | 76 | 3.2 | 8 | 0.41 |
| 13 | Slovenia | 337 | 247 | 459 | 6.6 | 15.9 | 0.93 | | 7 | Albania | 173 | 137 | 218 | 3.1 | 6.2 | 0.38 |
| 13 | Australia | 2997 | 2485 | 3614 | 5.9 | 11.2 | 0.7 | | 7 | Kazakhstan | 733 | 615 | 874 | 3 | 3.6 | 0.38 |
| 13 | United States of America | 41357 | 39880 | 42889 | 5.8 | 12 | 0.73 | | 7 | Mauritius | 52 | 29 | 92 | 2.5 | 4.1 | 0.29 |
| 13 | Canada | 5122 | 4574 | 5736 | 5.7 | 12.9 | 0.69 | | 8 | Croatia | 502 | 365 | 690 | 4.5 | 13 | 0.55 |
| 13 | Switzerland | 1012 | 842 | 1217 | 4.7 | 11.3 | 0.56 | | 8 | Bulgaria | 711 | 602 | 840 | 4.4 | 10.5 | 0.54 |
| 13 | United Kingdom | 7820 | 6959 | 8788 | 4.7 | 11.3 | 0.55 | | 8 | Honduras | 331 | 181 | 607 | 4.3 | 3.1 | 0.51 |
| 13 | Germany | 10394 | 9432 | 11454 | 4.5 | 12.3 | 0.56 | | 8 | Serbia | 715 | 596 | 858 | 4 | 10.6 | 0.49 |
| 13 | Estonia | 141 | 94 | 211 | 4.4 | 10.4 | 0.55 | | 8 | Estonia | 132 | 88 | 197 | 3.9 | 9.7 | 0.49 |
| 13 | Serbia | 764 | 642 | 909 | 4.4 | 11.3 | 0.53 | | 8 | Cuba | 894 | 770 | 1038 | 3.6 | 8.1 | 0.42 |

| | | | | | | | | | | | | | | | |
|---|---|---|---|---|---|---|---|---|---|---|---|---|---|---|---|
| 13 | United Arab Emirates | 192 | 111 | 332 | 4.4 | 1.7 | 0.67 | 8 | Germany | 9226 | 8766 | 9710 | 3.6 | 10.9 | 0.44 |
| 13 | Finland | 636 | 513 | 789 | 4 | 11.3 | 0.48 | 8 | Sri Lanka | 1188 | 680 | 2075 | 3.5 | 5.1 | 0.43 |
| 13 | Venezuela | 1293 | 1069 | 1564 | 3.5 | 4.6 | 0.35 | 8 | Austria | 869 | 745 | 1014 | 3.4 | 9.5 | 0.42 |
| 13 | Paraguay | 222 | 150 | 329 | 3.3 | 3.2 | 0.37 | 8 | Venezuela | 1261 | 1092 | 1456 | 3.4 | 4.4 | 0.36 |
| 13 | Jordan | 213 | 132 | 344 | 2.6 | 1.8 | 0.28 | 8 | South Africa | 2031 | 1647 | 2504 | 3.2 | 3.2 | 0.38 |
| 14 | Croatia | 581 | 475 | 710 | 5.5 | 15 | 0.66 | 8 | Cape Verde | 10 | 4 | 28 | 2 | 1.9 | 0.22 |
| 14 | Ireland | 537 | 415 | 695 | 4.8 | 10.2 | 0.56 | 9 | Latvia | 182 | 133 | 250 | 4.1 | 9.7 | 0.5 |
| 14 | New Zealand | 450 | 352 | 576 | 4.5 | 8.6 | 0.54 | 9 | France, Guadeloupe | 33 | 14 | 77 | 3.7 | 8.8 | 0.44 |
| 14 | Malta | 49 | 26 | 92 | 4.1 | 9.1 | 0.43 | 9 | Namibia | 74 | 36 | 154 | 3.7 | 2.4 | 0.41 |
| 14 | Cuba | 967 | 807 | 1158 | 4 | 8.8 | 0.46 | 9 | New Zealand | 375 | 268 | 525 | 3.5 | 7.2 | 0.41 |
| 14 | Czechia | 1090 | 917 | 1296 | 4 | 10.2 | 0.5 | 9 | Czechia | 954 | 824 | 1104 | 3.4 | 8.9 | 0.41 |
| 14 | Jamaica | 112 | 61 | 207 | 3.4 | 3.9 | 0.35 | 9 | Hungary | 771 | 632 | 941 | 3.3 | 8 | 0.42 |
| 14 | The Netherlands | 1500 | 1281 | 1756 | 3.3 | 8.2 | 0.41 | 9 | Paraguay | 202 | 144 | 283 | 3.1 | 2.9 | 0.35 |
| 15 | Slovakia | 544 | 410 | 721 | 4.4 | 9.9 | 0.55 | 9 | Argentina | 2159 | 1783 | 2614 | 3 | 4.7 | 0.36 |
| 15 | Denmark | 610 | 505 | 737 | 4 | 10.2 | 0.5 | 9 | Belarus | 555 | 456 | 676 | 3 | 6.1 | 0.38 |
| 15 | Argentina | 2529 | 1723 | 3712 | 3.7 | 5.5 | 0.44 | 9 | France, Martinique | 29 | 16 | 53 | 2.6 | 8.5 | 0.28 |
| 15 | Cyprus | 92 | 57 | 150 | 3.6 | 6.8 | 0.38 | 9 | Somalia | 216 | 107 | 435 | 2.4 | 1.1 | 0.29 |
| 15 | Syrian Arab Republic | 534 | 440 | 649 | 3 | 2.2 | 0.35 | 9 | Jordan | 187 | 125 | 280 | 2.3 | 1.6 | 0.25 |
| 15 | Yemen | 499 | 396 | 629 | 2.8 | 1.2 | 0.32 | 10 | Lithuania | 253 | 190 | 337 | 4 | 8.9 | 0.49 |
| 15 | Barbados | 13 | 5 | 35 | 2.7 | 4.6 | 0.28 | 10 | Iran, Islamic Republic of | 3404 | 3059 | 3788 | 3.2 | 3.7 | 0.36 |
| 15 | Iraq | 724 | 592 | 886 | 2.7 | 1.6 | 0.32 | 10 | The Netherlands | 1493 | 1322 | 1686 | 3 | 8.2 | 0.36 |
| 16 | Lithuania | 306 | 229 | 408 | 5 | 10.7 | 0.6 | 10 | Syrian Arab Republic | 508 | 418 | 617 | 2.9 | 2.1 | 0.34 |
| 16 | Latvia | 203 | 143 | 289 | 4.8 | 10.8 | 0.57 | 10 | Türkiye | 3534 | 3236 | 3859 | 2.9 | 4 | 0.37 |
| 16 | Montenegro | 63 | 53 | 75 | 4.3 | 9.9 | 0.49 | 10 | Iraq | 682 | 541 | 860 | 2.6 | 1.5 | 0.3 |
| 16 | Türkiye | 3718 | 3106 | 4451 | 3.2 | 4.3 | 0.39 | 10 | Yemen | 466 | 369 | 588 | 2.6 | 1.2 | 0.31 |
| 16 | Gaza Strip and West Bank | 93 | 46 | 188 | 2.8 | 1.7 | 0.36 | 10 | Saint Lucia | 4 | 2 | 8 | 1.6 | 2.2 | 0.26 |

| | | | | | | | | | | | | | | | |
|---|---|---|---|---|---|---|---|---|---|---|---|---|---|---|---|
| 16 | Mauritius | 53 | 29 | 97 | 2.6 | 4.2 | 0.29 | 11 | Cyprus | 87 | 50 | 150 | 3.4 | 6.4 | 0.36 |
| 16 | Trinidad and Tobago | 56 | 32 | 97 | 2.3 | 3.7 | 0.28 | 11 | Norway | 336 | 213 | 531 | 2.6 | 6 | 0.3 |
| 16 | Kenya | 658 | 365 | 1186 | 2.1 | 1.2 | 0.25 | 11 | Israel | 359 | 290 | 445 | 2.3 | 3.8 | 0.26 |
| 16 | Saint Lucia | 4 | 2 | 10 | 1.6 | 2.2 | 0.26 | 11 | Bahamas | 15 | 7 | 32 | 2 | 3.7 | 0.25 |
| 17 | Russian Federation | 11128 | 9457 | 13095 | 4 | 7.7 | 0.47 | 12 | Jamaica | 103 | 61 | 173 | 3.1 | 3.6 | 0.3 |
| 17 | Hungary | 854 | 753 | 969 | 3.8 | 8.8 | 0.49 | 12 | Lebanon | 218 | 149 | 319 | 2.8 | 3.8 | 0.36 |
| 17 | Lebanon | 246 | 176 | 343 | 3.2 | 4.2 | 0.41 | 12 | Poland | 2472 | 2249 | 2717 | 2.8 | 6.4 | 0.33 |
| 17 | Israel | 380 | 252 | 572 | 2.7 | 4.1 | 0.31 | 12 | Gaza Strip and West Bank | 85 | 42 | 172 | 2.6 | 1.6 | 0.33 |
| 18 | Norway | 429 | 342 | 538 | 3.6 | 7.7 | 0.42 | 12 | Barbados | 13 | 6 | 29 | 2.3 | 4.6 | 0.25 |
| 19 | Poland | 2607 | 2184 | 3112 | 3 | 6.8 | 0.36 | 12 | Kenya | 594 | 295 | 1197 | 2 | 1.1 | 0.23 |
| 19 | Uruguay | 180 | 122 | 265 | 3 | 5.3 | 0.37 | 13 | Trinidad and Tobago | 54 | 32 | 91 | 2.2 | 3.6 | 0.24 |
| 19 | Morocco | 538 | 297 | 975 | 1.3 | 1.4 | 0.14 | 13 | Morocco | 508 | 260 | 992 | 1.2 | 1.3 | 0.13 |
| 20 | Belarus | 572 | 428 | 764 | 3.3 | 6.3 | 0.41 | 15 | Uruguay | 159 | 107 | 235 | 2.5 | 4.7 | 0.32 |
| 20 | Ukraine | 1777 | 1510 | 2091 | 2.4 | 4.7 | 0.29 | 15 | Ukraine | 1722 | 1549 | 1914 | 2.2 | 4.6 | 0.28 |
| 21 | Algeria | 803 | 562 | 1147 | 1.8 | 1.7 | 0.21 | 15 | Algeria | 720 | 478 | 1085 | 1.6 | 1.5 | 0.19 |
| 22 | Tunisia | 138 | 95 | 201 | 0.88 | 1.1 | 0.1 | 16 | Tunisia | 125 | 82 | 190 | 0.8 | 1 | 0.09 |
| 24 | Curaçao | 2 | 0 | 12 | 0.47 | 1.1 | 0.04 | 22 | Curaçao | 2 | 0 | 18 | 0.47 | 1.1 | 0.04 |
| | Total | 842670 | | | 7.9 | 10.4 | 0.93 | | Total | 732151 | | | 6.8 | 9 | 0.78 |

#### Supplementary Table 2. Percentages of estimated age-specific incidence and mortality of liver cancer by sex, world region, word bank group and human development index, in 2024.

| | New cases | | | | | P value | Cramer's V | Liver cancer related deaths | | | | | | P value | Cramer's V |
|---|---|---|---|---|---|---|---|---|---|---|---|---|---|---|---|
| | Total, n | 0–14 years | 15–39 years | 40–64 years | 65+ years | | | | Total n | 0–14 years | 15–39 years | 40–64 years | 65+ years | | |
| **Sex** | | | | | | $< 0.001$ | 0.134 | Sex | | | | | | $< 0.001$ | 0.140 |

| | | | | | | | | | | | | | | |
|---|---|---|---|---|---|---|---|---|---|---|---|---|---|---|
| Females | 256,251 | 0.64% | 3.44% | 32.74% | **63.18%** | | | Females | 227,734 | 0.34% | 2.57% | 30.22% | **66.87%** | | |
| Males | 586,417 | 0.37% | 3.80% | **46.68%** | 49.15% | | | Males | 504,415 | 0.24% | 3.40% | 44.05% | **52.30%** | | |
| **HDI Category** | | | | | | < 0.001 | 0.159 | HDI Category | | | | | | < 0.001 | 0.163 |
| Very High HDI | 235,787 | 0.30% | 1.00% | 29.07% | **69.63%** | | | Very High HDI | 195,153 | 0.12% | 1.22% | 34.57% | **64.09%** | | |
| High HDI (excl. China) | 111,586 | 0.85% | 2.94% | 46.66% | **49.55%** | | | China | 303,783 | 0.10% | 3.46% | **52.47%** | 43.97% | | |
| China | 354,143 | 0.14% | 3.36% | 46.76% | **49.74%** | | | India | 39,408 | 0.55% | 4.72% | **56.35%** | 38.38% | | |
| Medium HDI (excl. India) | 57,151 | 0.81% | 7.79% | **49.58%** | 41.82% | | | High HDI (excl. China) | 102,954 | 0.68% | 3.40% | **57.88%** | 38.05% | | |
| India | 42,037 | 1.18% | 5.12% | **50.02%** | 43.68% | | | Medium HDI (excl. India) | 52,901 | 0.64% | 7.75% | **61.01%** | 30.60% | | |
| Low HDI | 41,964 | 1.73% | 16.50% | **52.48%** | 29.29% | | | Low HDI | 37,950 | 1.65% | 15.16% | **60.79%** | 22.40% | | |
| **World Bank Income Group** | | | | | | < 0.001 | 0.155 | World Bank Income Group | | | | | | < 0.001 | 0.162 |
| High income | 182,414 | 0.27% | 0.81% | 25.34% | **73.57%** | | | High income | 144,761 | 0.07% | 0.75% | 19.72% | **79.46%** | | |
| Upper middle income | 448,570 | 0.26% | 3.14% | 45.06% | **51.54%** | | | Upper middle income | 392,341 | 0.13% | 2.63% | 41.35% | **55.89%** | | |
| Lower middle income | 174,335 | 0.98% | 5.75% | **52.09%** | 41.18% | | | Lower middle income | 161,026 | 0.63% | 4.72% | **51.67%** | 42.98% | | |
| Low income | 35,885 | 1.23% | 15.17% | **50.14%** | 33.46% | | | Low income | 32,610 | 1.05% | 12.28% | **50.92%** | 35.75% | | |
| UN Region | | | | | | < 0.001 | 0.168 | UN Region | | | | | | < 0.001 | 0.170 |

| | | | | | |
|---|---|---|---|---|---|
| Northern Europe | 11,720 | 0.38% | 1.06% | 23.95% | **74.61%** |
| Western Europe | 27,051 | 0.19% | 0.82% | 25.26% | **73.73%** |
| Southern Europe | 24,896 | 0.07% | 0.47% | 28.99% | **70.47%** |
| Northern America | 46,492 | 0.50% | 1.32% | 28.27% | **69.91%** |
| South America | 28,244 | 0.96% | 2.57% | 31.92% | **64.54%** |
| Eastern Europe | 23,367 | 0.42% | 1.36% | 34.45% | **63.77%** |
| Central America | 12,108 | 2.04% | 2.68% | 32.05% | **63.23%** |
| Australia–New Zealand | 3,447 | 0.49% | 0.81% | 37.45% | **61.24%** |
| Caribbean | 3,654 | 0.38% | 3.45% | 38.04% | **58.13%** |
| Western Asia | 9,609 | 1.53% | 3.26% | 41.20% | **54.01%** |
| Eastern Asia | 425,329 | 0.14% | 2.91% | 43.17% | **53.79%** |
| South-Eastern Asia | 91,188 | 0.49% | 3.63% | **48.57%** | 47.30% |
| South Central Asia | 65,393 | 1.35% | 5.01% | **50.34%** | 43.30% |
| Southern Africa | 2,540 | 1.10% | 11.57% | **47.83%** | 39.49% |
| Northern Africa | 27,547 | 0.43% | 2.17% | **62.77%** | 34.62% |
| Melanesia | 1,123 | 2.85% | 6.59% | **56.46%** | 34.11% |
| Eastern Africa | 12,671 | 2.44% | 22.36% | **46.83%** | 28.37% |

| | | | | | |
|---|---|---|---|---|---|
| Western Europe | 24,137 | 0.05% | 0.63% | 19.29% | **80.03%** |
| Northern Europe | 10,465 | 0.06% | 0.76% | 19.47% | **79.70%** |
| Southern Europe | 21,453 | 0.03% | 0.37% | 22.14% | **77.46%** |
| Australia–New Zealand | 2,978 | 0.10% | 0.97% | 23.20% | **75.72%** |
| Northern America | 35,234 | 0.11% | 1.31% | 22.97% | **75.62%** |
| Eastern Europe | 22,506 | 0.08% | 1.20% | 32.15% | **66.56%** |
| South America | 25,945 | 0.43% | 2.36% | 30.75% | **66.46%** |
| Central America | 11,497 | 0.75% | 2.91% | 30.80% | **65.54%** |
| Caribbean | 3,376 | 0.24% | 2.64% | 37.41% | **59.72%** |
| Eastern Asia | 356,687 | 0.07% | 2.48% | 39.33% | **58.12%** |
| Western Asia | 8,882 | 0.82% | 2.58% | 40.53% | **56.07%** |
| South-Eastern Asia | 84,799 | 0.38% | 3.04% | **48.48%** | 48.11% |
| South Central Asia | 61,311 | 0.75% | 3.96% | **49.43%** | 45.87% |
| Southern Africa | 2,302 | 0.96% | 10.12% | **46.74%** | 42.18% |
| Melanesia | 959 | 1.04% | 5.21% | **58.50%** | 35.25% |
| Northern Africa | 24,979 | 0.35% | 2.16% | **62.42%** | 35.07% |
| Eastern Africa | 11,232 | 2.13% | 18.27% | **48.23%** | 31.37% |

| | | | | | | | | | | | | |
|---|---|---|---|---|---|---|---|---|---|---|---|---|
| Middle Africa | 7,783 | 0.87% | 20.52% | **52.82%** | 25.79% | | Middle Africa | 6,939 | 0.85% | 16.41% | **54.19%** | 28.55% |
| Western Africa | 18,766 | 1.14% | 20.30% | **54.02%** | 24.54% | | Western Africa | 16,715 | 0.96% | 16.95% | **54.99%** | 27.10% |

Note: HDI, human development index; UN, United Nation. *, excluded in the association analyses. P values of chi-square test are shown.

#### Supplementary Table 3. Correlation of HDI and GNI with incidence and mortality, respectively.

| | | **Incidence ASR** | | **Mortality ASR** | |
|---|---|---|---|---|---|
| **Indicator** | **Age Group** | **Pearson r (95% CI)** | **p-value** | **Pearson r (95% CI)** | **p-value** |
| HDI | | | | | |
| | 0-14 yr | 0.217 (0.050, 0.373) | 0.012 | -0.045 (-0.221, 0.134) | 0.621 |
| | 15-39 yr | -0.585 (-0.679, -0.472) | <0.001 | -0.590 (-0.683, -0.478) | <0.001 |
| | 40-64 yr | -0.260 (-0.393, -0.116) | <0.001 | -0.326 (-0.452, -0.187) | <0.001 |
| | 65+ yr | -0.048 (-0.195, 0.100) | 0.523 | -0.078 (-0.223, 0.071) | 0.303 |
| GNI | | | | | |
| | 0-14 yr | 0.123 (-0.048, 0.286) | 0.158 | -0.094 (-0.267, 0.085) | 0.303 |
| | 15-39 yr | -0.406 (-0.528, -0.267) | <0.001 | -0.416 (-0.537, -0.277) | <0.001 |
| | 40-64 yr | -0.210 (-0.347, -0.064) | 0.005 | -0.270 (-0.402, -0.127) | <0.001 |
| | 65+ yr | -0.043 (-0.190, 0.106) | 0.572 | -0.072 (-0.217, 0.077) | 0.345 |

Note: HDI, human development index; GNI, Gross National Income; yr, years.
